# Characterizing the genetics of complex chronic pain profiles: dimension-reduction genome wide association in the UK Biobank Experience of Pain questionnaire

**DOI:** 10.64898/2026.12.09.26370056

**Authors:** Keira J.A. Johnston, Johanna Staples-Ager, Kayla Retallick-Townsley, Joel Gelernter, Kristen Brennand, Laura M. Huckins

**Affiliations:** Department of Psychiatry, Yale University School of Medicine, New Haven, Connecticut, CT USA; Department of Genetics and Genomics, Icahn School of Medicine at Mount Sinai, New York, NY USA; Icahn Institute of Genomics and Multiscale Biology, Icahn School of Medicine at Mount Sinai, New York, NY USA; Nash Family Department of Neuroscience, Friedman Brain Institute, Icahn School of Medicine at Mount Sinai, New York, NY USA; Veterans Affairs Connecticut Healthcare System, West Haven, CT USA; Department of Population Health, University of Bath, Bath, UK

## Abstract

**Background:** Chronic pain is a common, often debilitating experience, with a significant heritable component. Previous genetic studies have examined chronic pain as a symptom or vital sign, as well as diagnoses where chronic pain is a main symptom. We used the UK Biobank 2019 Experience of Pain questionnaire to examine chronic pain, as both a collection of individual complex traits, and as an underlying concept that could be examined through dimension-reduction of the entire questionnaire.

**Methods:** We performed genome wide association studies of 58 EOP items that met phenotype quality control criteria in 168078-173927 UKB participants with REGENIE. We then performed phenotypic imputation followed by Factor Analysis of Mixed Data (FAMD) to reduce the EOP questionnaire in dimension. We then performed GWAS on the Dimensions with eigenvalue > 1 (first 14 dimensions). We examined heritability and genetic correlations amongst individual-question traits, amongst dimensions, and dimension 1-5 vs other chronic pain traits. We partitioned heritability using stratified-LDSC. We then used S-PrediXcan to investigate genetically regulated gene expression (GREX) associated with Dimension 1 and performed tissue and gene-pathway enrichment tests to find tissues and gene sets enriched for Dimension 1 genes.

**Results:** Dimension 1 explained almost 20% variance across the Experience of Pain. The first 5 Dimensions can be loosely described (based on loadings) as ‘little energy over past two weeks’, ‘hopelessness over the last two weeks’, ‘mobility problems today’, ‘recurring headaches’ and ‘fatigue or exhaustion’.

We found that PC-GWAS applied to EOP was a valid and powerful way to find trait-associated variants. Dimension 1 was significantly heritable. More than 400 significant gene-tissue associations were found, and Dimension 1 heritability was overrepresented in functionally and evolutionarily relevant regions undergoing negative selection.

## Introduction

Chronic pain is a common condition with significant negative socioeconomic and quality of life effects. Global prevalence of chronic pain is around 20%, and high impact chronic pain is 10%. In one study in the USA prevalence of chronic pain increased from 20-24.3 percent in the period from 2019-2023^1–3^. Chronic pain treatment is frequently complicated, and often not effective, with some pharmacological treatments such as opioids associated with potentially severe negative side effects.

Chronic pain can be considered as a symptom, but can also be examined as a complex disease trait in its own right^4,5^. Redefinition of pain by IASP^6^ emphasizes the subjective and highly personal nature of pain.

Many previous validated questionnaire tools^7,8^, and non-validated basic questionnaires, have been used to derive chronic pain phenotypes and to successfully find associated variants^9–12^. They can be used to assess different aspects of pain experience (severity, location, temporal nature or duration, impact on daily living, likelihood of underlying neuropathic mechanism). UK Biobank^13,14^ is a large (N ∼ 0.5 million participants) biobank with participants recruited in middle age from around the UK, with a wide range of genomic, imaging, biomarker, medical history, and questionnaire data available^13,14^. At baseline, all participants were asked a basic questionnaire on pain location and duration for a range of body sites (Field 6159). Additionally, there is also pain and chronic-pain condition related information available in the form of linked electronic health record data (e.g., ICD, Read2 codes for chronic pain conditions, findings, and symptoms). Finally, in 2019 a subset of UKB participants was invited to complete another questionnaire on pain ‘Experience of Pain’ (Category 154).

The Experience of Pain questionnaire was created by a team of leading experts on chronic pain, containing over 123 items and divided into ten sections; introductory checks, medical conditions, location of pain, nature of pain, headache, legs & feet, impact of pain, health outcomes, current depression, and fatigue. Many sections draw from or are adapted from existing pain assessment tools (e.g., Michigan Neuropathy Screening Instrument) (see UK Biobank Resource ID 2718).

In addition to deriving a single trait through literature, clinical knowledge, or previous-study driven algorithm, it is also possible to apply a data-driven dimension reduction approach to extract a chronic pain phenotype. Similar approaches to GWAS have been applied in crop and livestock samples^15,16^, and can greatly increase power to find trait-associated variants, that are likely to have pleiotropic or over-arching relationships across e.g., plant architecture, or sets of breeding traits.

In this study, we examine relationships between traits in the UK Biobank Experience of Pain questionnaire, by first examining phenotype-level correlations between traits. We then perform genome wide association studies of each question followed by genetic correlations amongst questions. We then apply Factor Analysis of Mixed Data analysis to extract dimensions that represent the entire questionnaire and examine their loadings onto the original EOP questions. We also perform GWAS of the first dimension (Dimension 1). We examine genetic overlap between Dimension 1 and each question, and we apply transcriptomic imputation to identify Dimension-1-associated GREX in 49 tissues. We also interrogate functional consequences of trait associated variation through stratified linkage disequilibrium score regression (s-LDSC) to decompose trait heritability.

## Methods

### Exploring relationships between Experience of Pain items

As an initial exploration of dimension reduction in the Experience of Pain (EOP) questionnaire we performed principal components analysis (PCA) in R. We first removed question items with more than 25% missingness across the full 178235 EOP respondent sample. We removed invariant items (i.e., items where all participants answer ‘no’ or have an identical trait value). We then applied R ‘na.omit’ to the full dataset. This resulted in an input dataset for PCA of 142557 participants and 59 question items. We examined how well each question item was represented by each PC1-5 through cosine-squared plots, using this information to categorize facets of pain that each PC may represent.

To derive a trait for GWAS we applied a more rigorous dimension-reduction approach and maximized both sample size and retained information with imputation. We imputed missing values across all question items using R package missRanger, a method that chains random forests to impute data in mixed-data-type datasets. This results in 178235 participants and 58 questions (variables). We then applied R package FactoMineR function FAMD (Factor Analysis for Mixed Data) to derive the first 20 components (dimensions). The first 14 have eigenvalues > 1 and so were taken forward for GWAS (14 separate GWAS).

### Genome wide association studies

We carried out a total of 72 GWAS (58 each-question and 14 dimensions from FAMD) using REGENIE version 4.1.2. REGENIE^17^ comprises two separate steps (1 and 2), and is part of a group of other similar two-step GWAS methods that includes SAIGE, fastGWA, and BOLT-LMM. In REGENIE Step 1, a set of high-quality genotyped SNPs are partitioned into blocks and a set of ridge regression predictions are calculated per-block. All predictions are then combined, significantly reducing dataset size (e.g., 500,000 SNPs with block size 1000 and 5 ridge regressions reduces the data points to 2,500 predictors). Predictors are further combined using another ridge regression into a single predictor that is then decomposed into 23 (1 per chromosome) predictions, to apply a leave-one-chromosome-out (LOCO) approach. These LOCO predictions are then taken forward to Step 2 as covariates in each regression of imputed SNP on phenotype. Further technical information and comparison between methods can be found in the original REGENIE publication.

### Preparing phenotype data for GWAS

#### Experience of Pain Questionnaire questions

The experience of pain (EOP) questionnaire was administered as part of UK Biobank online follow up in 2019, and 178,235 UKB participants completed the questionnaire which contains 151 items (questions) in total. Further information on the full questionnaire can be found at UK Biobank Resource 2718. We retained question items with less than 5% missingness (binary i.e., yes/no question items) and 15% missingness (quantitative question items, note that Likert questions were also recoded as quantitative), and removed those that were invariant (all participants answer ‘no’, for example). We converted two question items from ‘year X occurred’ to a duration item (time between date given for year surgery occurred and date EOP completed, time between when worst headaches began and date EOP completed). We dummy-coded the sites of pain on the body variables (i.e., one question on sites of pain in the body in the past week with many sites as possible answers becomes several separate variables each 0/1). We removed variables related to EOP administration (date invitation to complete survey sent Field 30007, invitation accepted or not Field 30065). After these filters, 58 questions remained [Table S1].

We assessed missingness amongst the 58 traits (Table S2), and this varied extensively with no clear groups. Therefore, we analyzed each of the 58 traits separately (i.e., 58 REGENIE runs) to maximize retained samples per GWAS. We applied Inverse Normal Transformation (INT) to normalize quantitative traits (N = 20 traits of 58) prior to running REGENIE.

### REGENIE Step 1

#### Genotype data quality control

We identified genotyped SNPs as those listed in ‘ukb_snp_qc.txt’ (UK Biobank Resource 1955), and filtered them for duplicate variants, minor allele frequency (>1%), minor allele account (> 100), and Hardy-Weinberg equilibrium (p = 1 × 10^−15^), as recommended for REGENIE analyses in UK Biobank^18^. We also filtered for long-range linkage disequilibrium using ‘high-LD-regions-hg19-GRCh37.txt’, which is available for download as a resource for R ‘plinkQC’ github^19,20^. This resulted in a set of 524,622 SNPs. Block size was set at 1000 SNPs.

#### Sample data

We identified samples (participants) whose genotype data did not indicate sex chromosome aneuploidy (UK Biobank Field 22019), whose genetic sex (Field 22001) matched reported gender (Field 31), and who were not outliers in terms of autosomal heterozygosity (Field 22027).

#### Covariate preparation

We took the previously prepared genotype dataset and LD-pruned using PLINK indep-pairwise 1000 5 0.2, then used this pruned SNP set for ancestry PCA using PLINK --pca-approx to obtain the first 40 genetic principal components. Note that UK Biobank does provide a set of the first 40 genetic ancestry PCs, but these are calculated using only white British genetic ancestry UKB participants. Since we include UKB participants of any genetic ancestry in this analysis we derived this custom set of principal components. We performed Tracy-Widom testing and examined cumulate proportion of variance explained by each ancestry PC and determined 15 PCs to be an appropriate number to include as covariates to adjust for population structure (explaining 90.9% genotype variance). We also include genotyping batch (Field 22000), array (derived from Field 22000), sex (Field 31), and age at recruitment (Field 21022) as GWAS covariates.

### Genome wide association studies

#### Experience of Pain individual questions

We applied REGENIE step 2 using UKB v3 BGEN files (imputed genotype) as input, filtering for MAC > 20 and INFO > 0.3, and for participants (samples) meeting quality control thresholds described above.

For binary traits (questions), we additionally applied options ‘--firth --approx --pThresh 0.05’. Briefly, a fast approximate Firth logistic regression test can be specified for REGENIE GWAS. Firth regression falls under the umbrella of penalized likelihood regression methods, and acts to mitigate biases introduced by small sample sizes and rare event (extreme case-control imbalances). Certain binary traits showed case proportions as low as 1% indicating Firth use is appropriate.

We ran REGENIE step 2 per-chromosome (chromosomes 1-22).

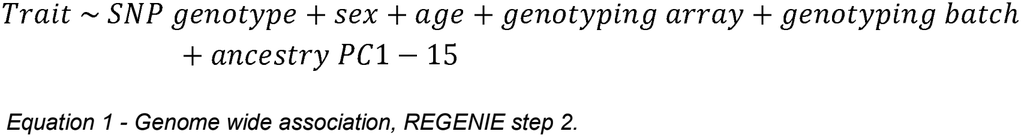

#### Dimensions (FAMD components)

We applied REGENIE step 2 (default, quantitative traits) using UKB v3 BGEN files (imputed genotype) as input, filtering for MAC > 20 and INFO > 0.3, and for participants (samples) meeting QC thresholds described above.

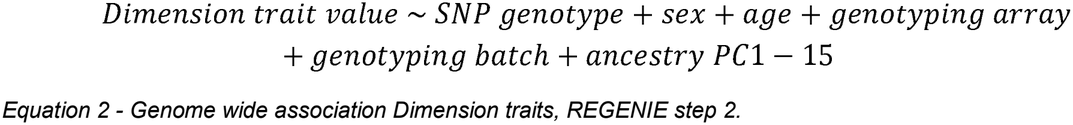

Note we retain only SNPs with minor allele frequency (MAF) > 0.01 for downstream analyses and further investigation.

#### Linkage disequilibrium score regression for heritability, assessment of polygenicity and population structure, and genetic correlations

We applied linkage disequilibrium (LD) score regression (LDSR) using both ‘ldsc’^21^ software (munge_sumstats.py and ldsc.py scripts for munging and heritability estimates) and GenomicSEM^22^ built-in multivariable LDSR (‘ldsc’) function, using custom LD-scores for the GWAS sample population throughout (see Supplement). Sample and population prevalences were set to ‘NA’ to reflect lack of this information for many traits. This does not invalidate the analysis and simply means output (genetic correlation values, r_g_, SNP-heritability, h2) is delivered on an observed rather than liability scale. We tested for significant genetic correlation amongst the each-question traits, amongst the 14 Dimensions, and between Dimension 1 and a range of psychiatric, neurodevelopmental, and pain and chronic pain related traits.

We identified significant genetic correlations amongst each-question GWAS analyses by estimating a confidence interval r_g_ +/− 4.17 x SE, where 4.17 is the critical Z value for a two-tailed test using the standard normal distribution at an alpha of 0.05/1653 tests (Bonferroni correction for all pairwise comparisons between 58 total each-question traits). We identified significant genetic correlations the same way amongst Dimensions 1-14 GWAS, with critical Z = 3.45 (0.05/all pairwise comparisons between 14 traits). Comparisons where the r_g_ confidence interval does not include zero were taken as significant. For comparisons between Dimensions1-5 and psychiatric, neurodevelopmental, and other pain traits a Bonferroni correction is applied to LDSC p values.

#### Transcriptomic imputation and Transcriptome-wide association study

We performed transcriptomic imputation and TWAS using S-PrediXcan, applying the latest MASHR predictor models for 49 GTEX tissues to GWAS summary statistics for Dimension 1 to find genetically regulated gene expression (GREX) significantly associated with Dimension 1. The latest mashr models for 49 GTEx tissues were downloaded from predictDB^23^ and S-PrediXcan software from the Im Lab github^24^.

#### S-PrediXcan tissue significance thresholds

We applied a per-tissue Bonferroni correction (0.05/N genes tested in tissue), and an experiment-wide Bonferroni p value correction (0.05/total number of tests across all tissues).

**Table 1:** per-tissue p value significance thresholds.

| **tissue** | **tissue_bonferroni_p** |
|---|---|
| mashr_Adipose_Subcutaneous | 3.47E-06 |
| mashr_Adipose_Visceral_Omentum | 3.50E-06 |
| mashr_Adrenal_Gland | 3.78E-06 |
| mashr_Artery_Aorta | 3.56E-06 |
| mashr_Artery_Coronary | 3.70E-06 |
| mashr_Artery_Tibial | 3.53E-06 |
| mashr_Brain_Amygdala | 4.02E-06 |
| mashr_Brain_Anterior_cingulate_cortex_BA24 | 3.81E-06 |
| mashr_Brain_Caudate_basal_ganglia | 3.64E-06 |
| mashr_Brain_Cerebellar_Hemisphere | 3.73E-06 |
| mashr_Brain_Cerebellum | 3.67E-06 |
| mashr_Brain_Cortex | 3.60E-06 |
| mashr_Brain_Frontal_Cortex_BA9 | 3.65E-06 |
| mashr_Brain_Hippocampus | 3.81E-06 |
| mashr_Brain_Hypothalamus | 3.75E-06 |
| mashr_Brain_Nucleus_accumbens_basal_ganglia | 3.65E-06 |
| mashr_Brain_Putamen_basal_ganglia | 3.75E-06 |
| mashr_Brain_Spinal_cord_cervical_c-1 | 3.94E-06 |
| mashr_Brain_Substantia_nigra | 4.08E-06 |
| mashr_Breast_Mammary_Tissue | 3.50E-06 |
| mashr_Cells_Cultured_fibroblasts | 3.66E-06 |
| mashr_Cells_EBV-transformed_lymphocytes | 4.16E-06 |
| mashr_Colon_Sigmoid | 3.56E-06 |
| mashr_Colon_Transverse | 3.51E-06 |
| mashr_Esophagus_Gastroesophageal_Junction | 3.59E-06 |
| mashr_Esophagus_Mucosa | 3.50E-06 |
| mashr_Esophagus_Muscularis | 3.50E-06 |
| mashr_Heart_Atrial_Appendage | 3.65E-06 |
| mashr_Heart_Left_Ventricle | 3.88E-06 |
| mashr_Kidney_Cortex | 4.63E-06 |
| mashr_Liver | 4.04E-06 |
| mashr_Lung | 3.40E-06 |
| mashr_Minor_Salivary_Gland | 3.70E-06 |
| mashr_Muscle_Skeletal | 3.82E-06 |
| mashr_Nerve_Tibial | 3.32E-06 |
| mashr_Ovary | 3.74E-06 |
| mashr_Pancreas | 3.75E-06 |
| mashr_Pituitary | 3.50E-06 |
| mashr_Prostate | 3.56E-06 |
| mashr_Skin_Not_Sun_Exposed_Suprapubic | 3.42E-06 |
| mashr_Skin_Sun_Exposed_Lower_leg | 3.36E-06 |
| mashr_Small_Intestine_Terminal_Ileum | 3.66E-06 |
| mashr_Spleen | 3.65E-06 |
| mashr_Stomach | 3.65E-06 |
| mashr_Testis | 2.87E-06 |
| mashr_Thyroid | 3.33E-06 |
| mashr_Uterus | 3.90E-06 |
| mashr_Vagina | 3.99E-06 |
| mashr_Whole_Blood | 4.05E-06 |
| experiment_wide | 7.48E-08 |

#### Tissue enrichment analysis

We performed binomial tests of enrichment using R ‘binom.test’ enrichment (R ‘binom.test’, x = significant findings in current tissue, n = significant findings across all tissues, p = proportion of tests carried out in current tissue), asking whether a tissue has more or fewer significant GREX results than expected by chance.

#### Gene pathway enrichment

We used R package ‘gprofiler’ ‘gost’ function to test for enrichment of Dimension 1-GREX genes in GO, KEGG, and Reactome pathways, with all genes tested across all tissues in S-PrediXcan as custom background. We applied Bonferroni correction using ‘gost’ ‘correction_method=”bonferroni”’.

#### Stratified linkage disequilibrium score regression (S-LDSC)

In order to partition Dimension 1 heritability into functional categories, partitioned heritability (S-LDSC^25^) at baseline was performed using the CBTIIT ldsc port^26^ (Python 3.9 port of Bulik-Sullivan et al^21,27,28^ original LDSC), with the 1000 Genomes Phase 3^29^ European ancestry panel as LD reference and functional annotations from baseline-LD model v2.2. We used reference data and annotation files available at Zenodo record 7768714.

## Results

### PC1 explains 17.8% variance in Experience of Pain and best represents fatigue, tiredness, and low energy items

**Figure 1.**
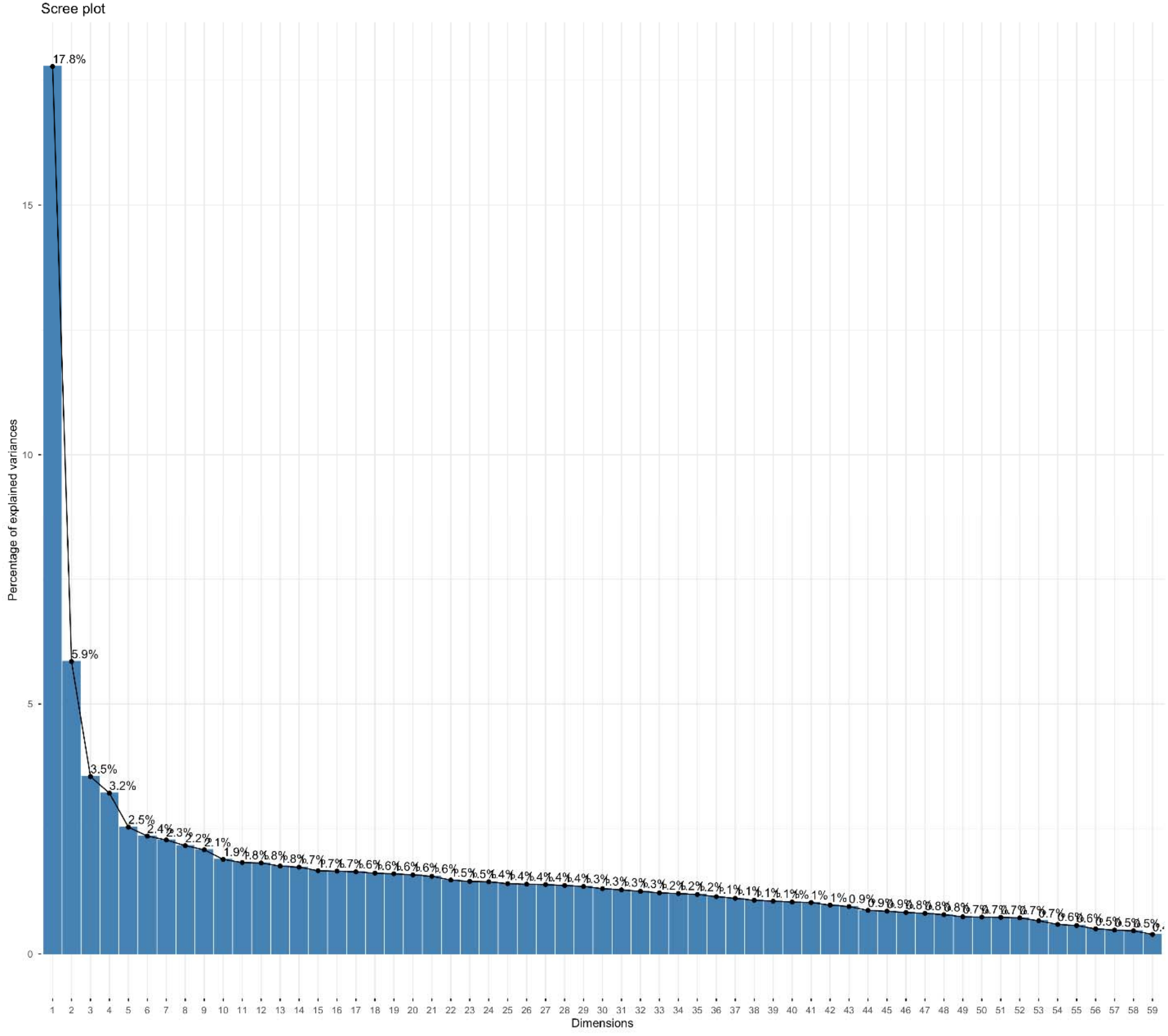
Scree plot showing variance in Experience of Pain explained by each principal component.

**Figure 2.**
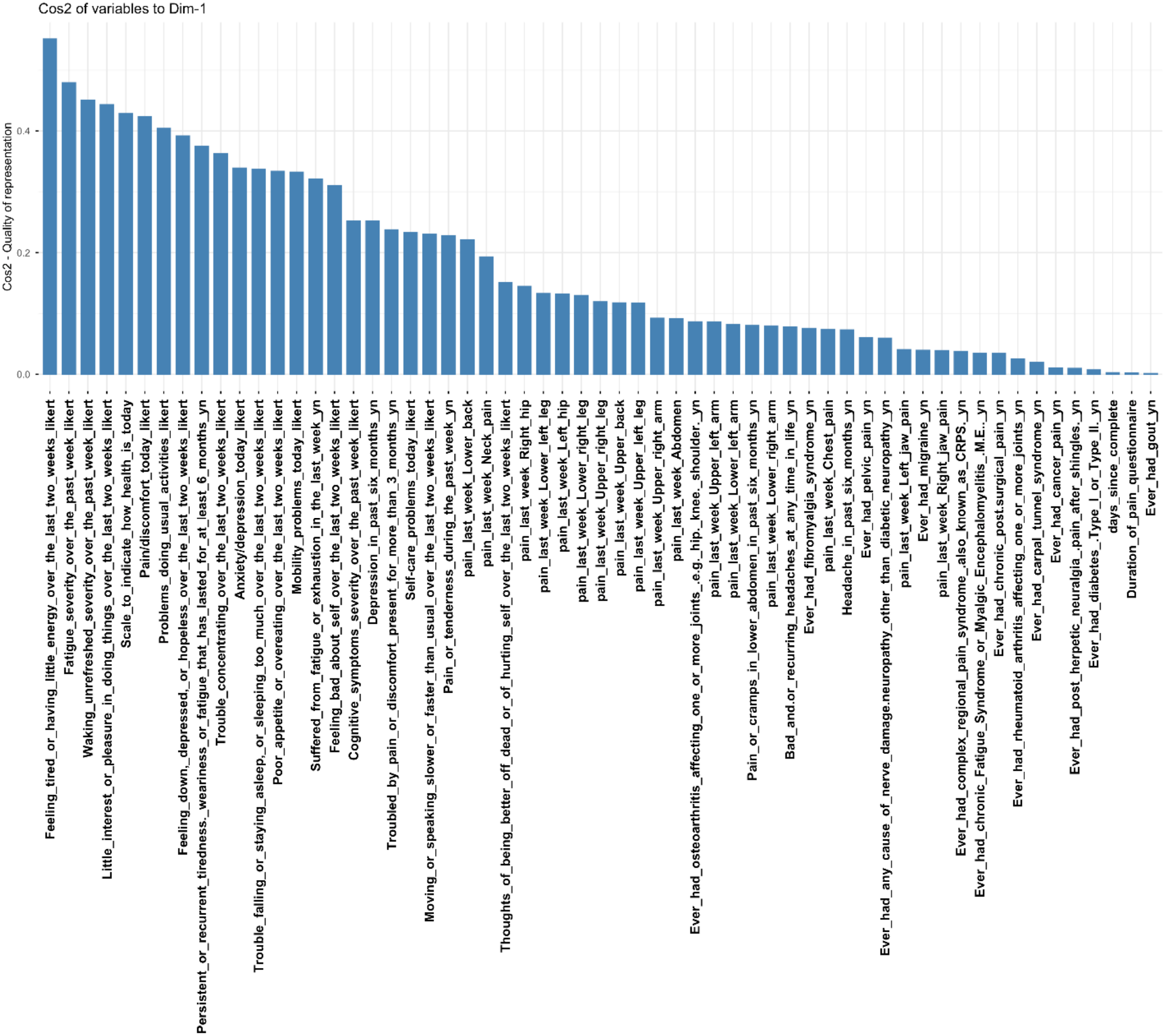
Cosine-squared plot for PC1.

PCA indicated that the first PC best represents items including ‘feeling tired or having little energy over the last two weeks’, ‘waking unrefreshed severity over the past week’, and ‘fatigue severity over the past week’ (Fig 1, Fig 2). However, items related to low mood, depression, and pain ratings also appear relatively highly in this cosine-squared plot (e.g., ‘little interest or pleasure in doing things over the last two weeks’ is the fourth-largest contributor to PC1).

### Dimension 1 explains 19.97% of variance in Experience of Pain

**Figure 3.**
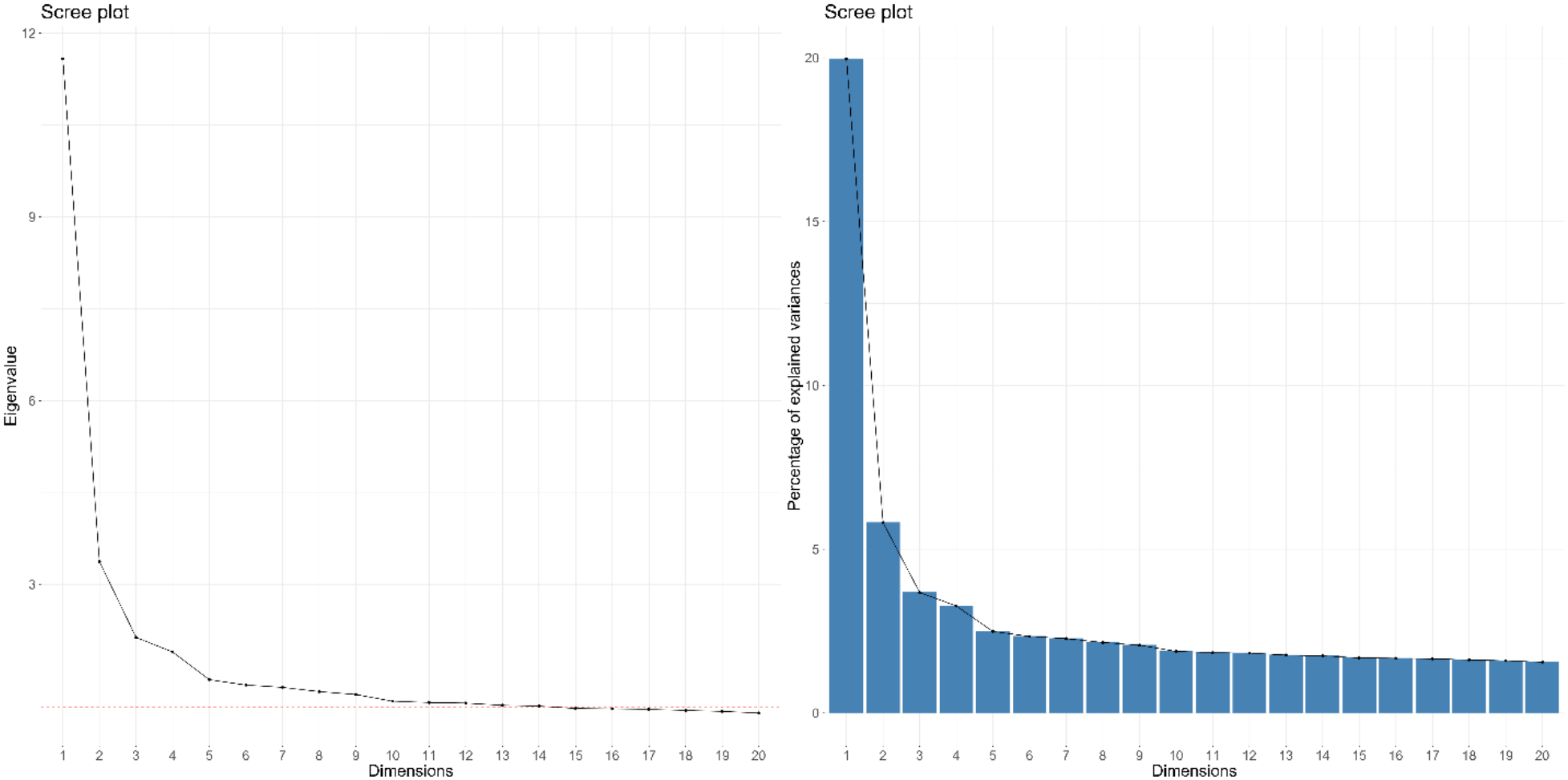
Scree plot for FAMD Dimensions 1-20. Left hand panel = eigenvalue per dimension, right hand panel = percentage of explained variance.

Factor Analysis of Mixed Data (FAMD) dimension reduction analyses showed Dimension 1 explains 19.97% of variance in Experience of Pain. Contributions to Dimension 1 were highest for ‘little energy over the last two weeks’ (4.8%), fatigue severity over the last week (4.2%), and ‘waking unrefreshed severity over the past week’ (4%).

### Comparison of PCA and FAMD

**Figure 4:**
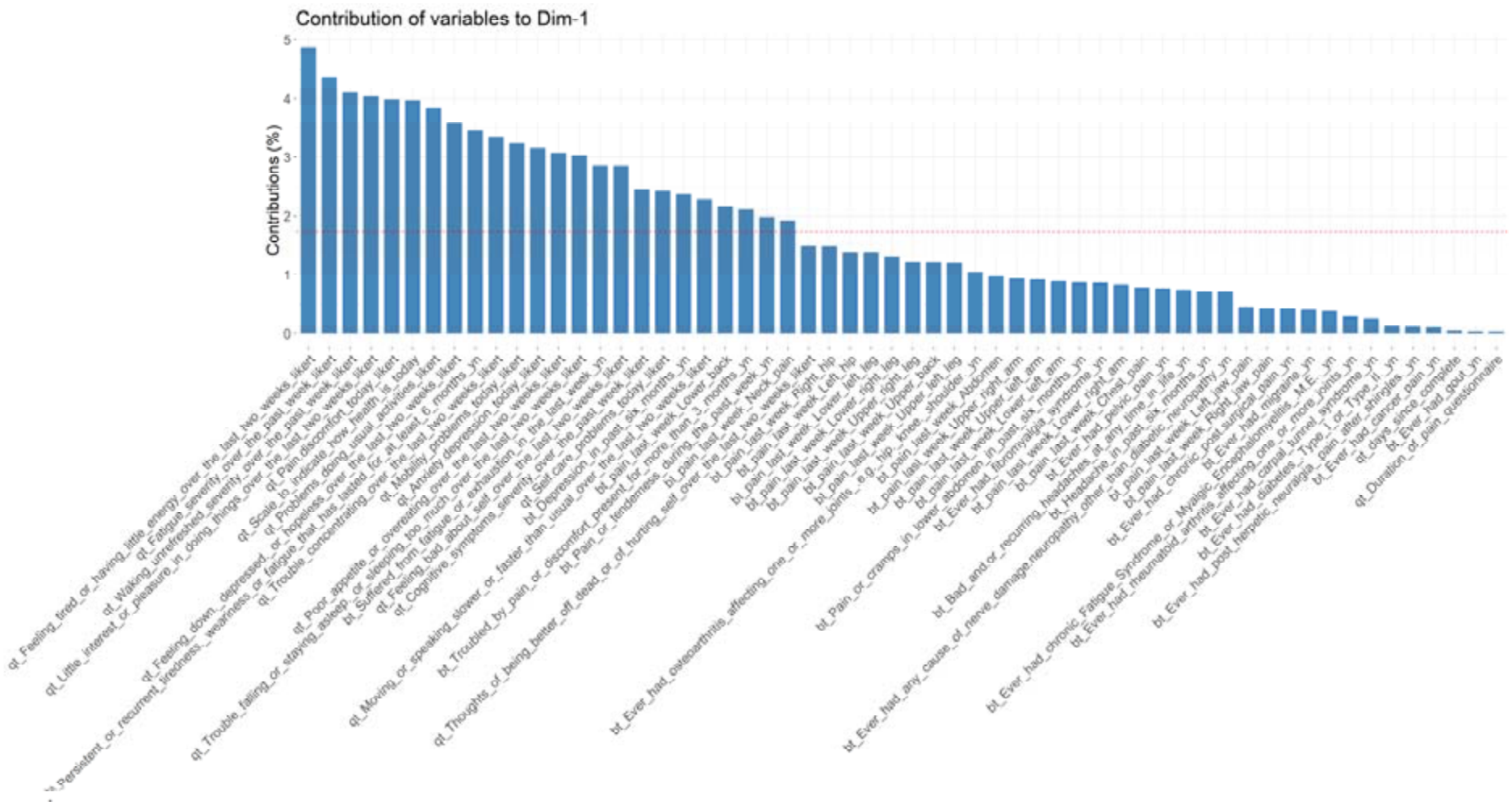
contributions to defining Dimension 1 in FAMD.

PCA and FAMD are broadly similar - both indicate a first dimension (Dimension 1, PC1) that explains ∼20% of variance in Experience of Pain, and the first 5 dimensions are similar in terms of variable loadings (i.e., the first dimension can be broadly labeled ‘tiredness and fatigue’, the second ‘depressed mood’ and so on). Dimension 1 explains slightly more variance in Experience of Pain (19.97% vs 17.8%), most likely due to increase in power as more samples can be retained in FAMD through imputation. Similarity in variance explained and factor loadings between PCA and FAMD suggests imputation applied prior to FAMD was appropriate.

### Dimension 2-5 capture different aspects of pain experience

**Figure 5:**
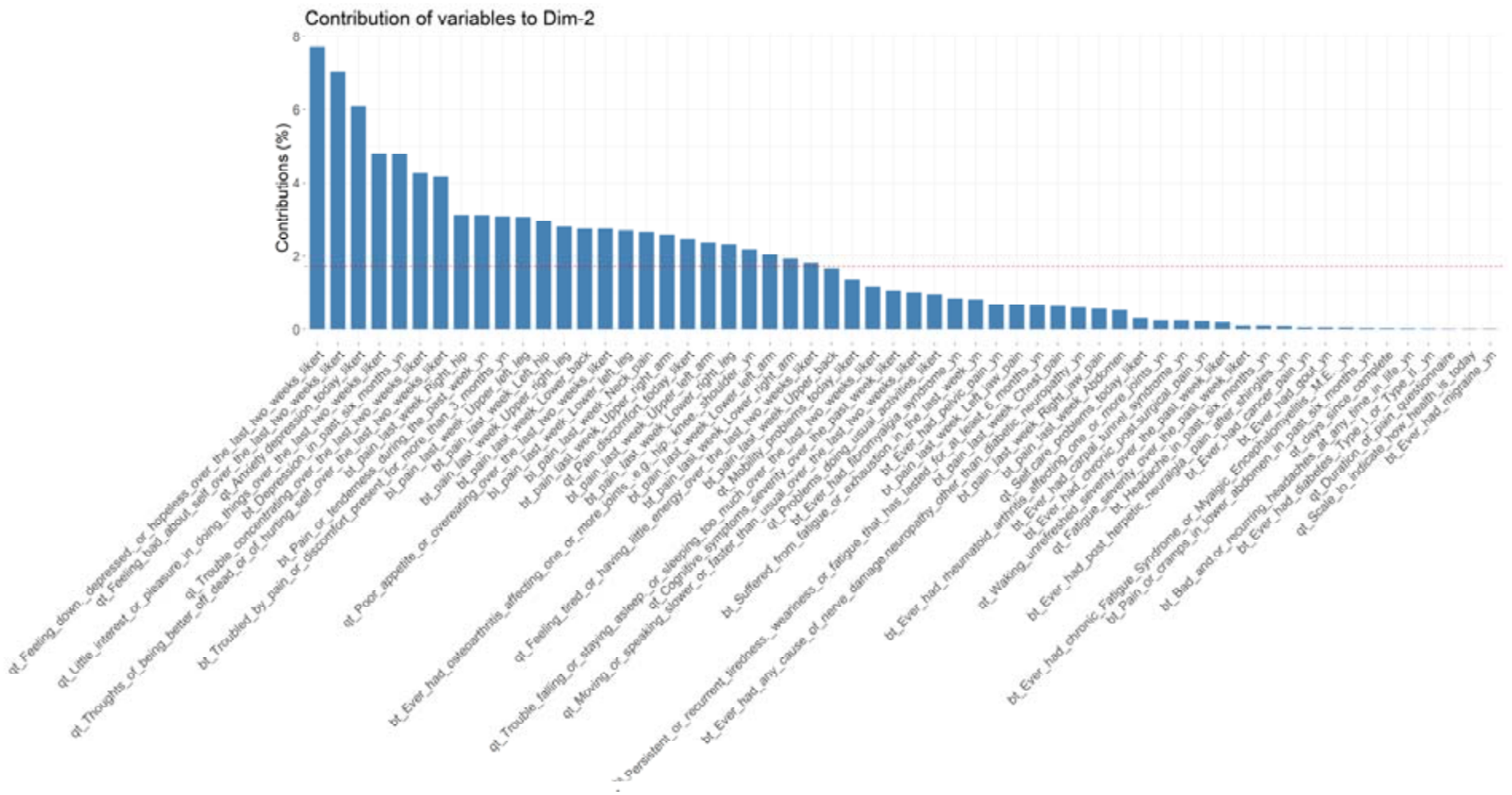
Contributions to Dimension 2.

Dimension 2 accounts for 5.81% of the overall variance in Experience of Pain. Contributions to Dimension 2 were highest for ‘feeling down, depressed or hopeless over the last two weeks’ (7.71%), ‘feeling bad about self over the last two weeks’ (7.02), ‘anxiety or depression today’ (6.08), and ‘little interest or pleasure in doing things over the last two weeks’ (4.79). More pain-centric variables like ‘pain in last week right hip’ (contributing 3.12 % to Dimension 2) feature lower in the rankings.

**Figure 6:**
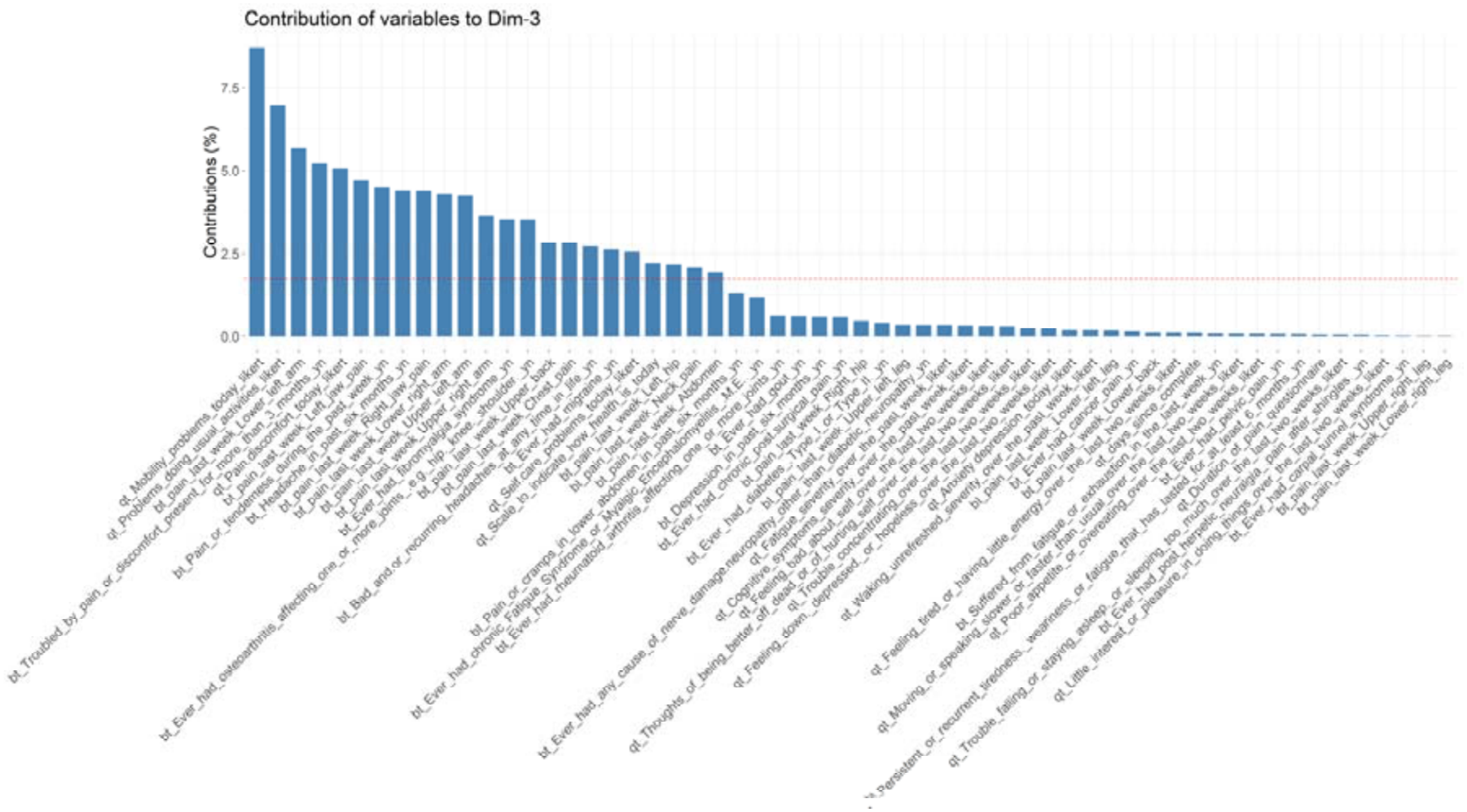
variable contributions to Dimension 3.

Dimension 3 explains 3.68% of overall variance in Experience of Pain, with variables contributing the most to its definition being ‘mobility problems today’ (8.7%), ‘problems doing usual activity’ (6.97%), followed by variables more closely describing pain symptoms rather than impact of pain on daily living. The rest of the top 10 contributors are these pain symptom variables and contribute 4.27-5.66% to Dimension 3.

**Figure 7:**
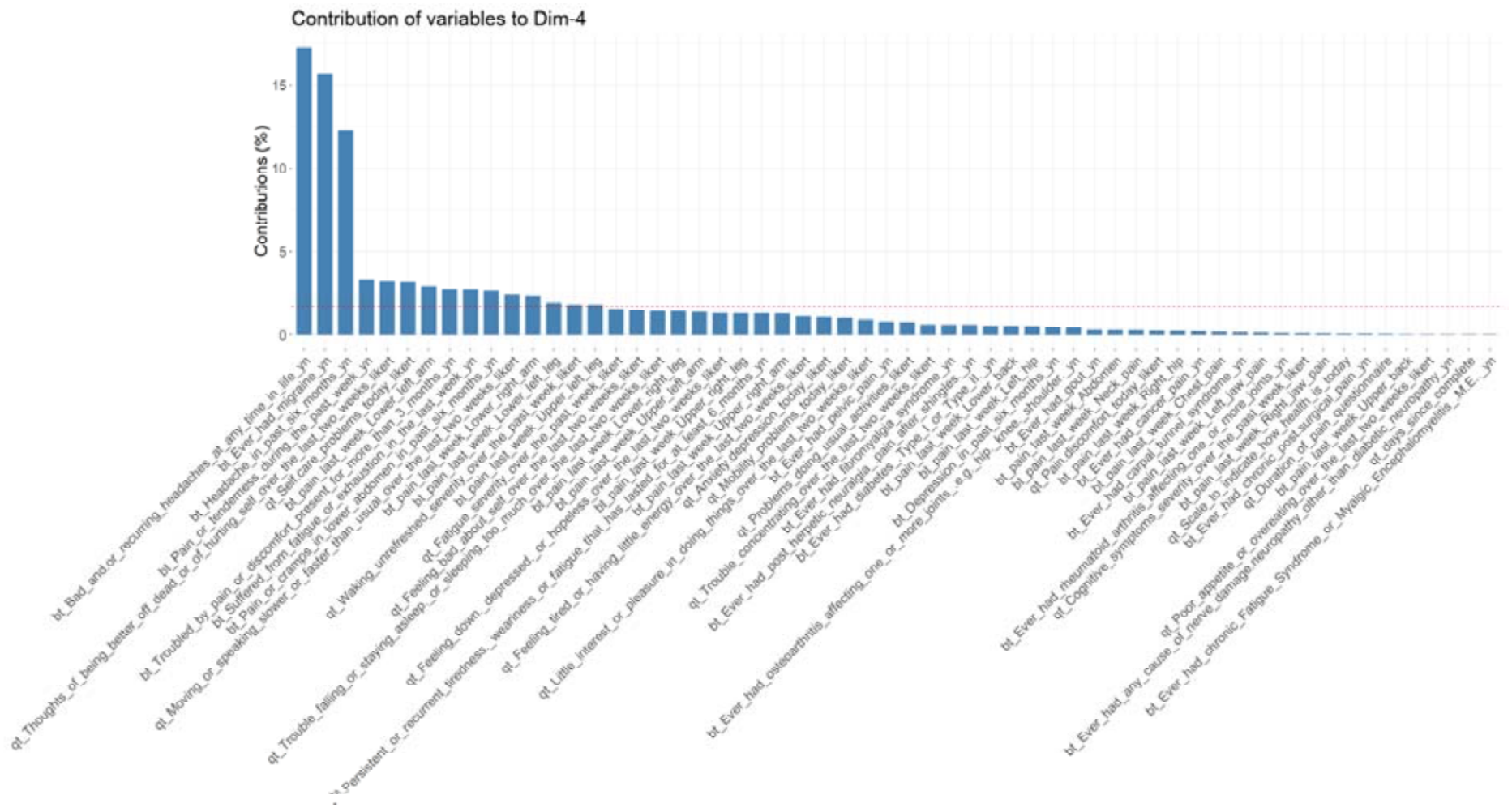
contributions to Dimension 4.

Variables contributing most to Dimension 4 include those related to migraine and headaches (‘bad or recurring headaches at any time in life’ 17.25%), suicidal / self-injury related thoughts (‘thoughts of being better off dead or of hurting self over last two weeks’ 3.17%), and pain (‘pain last week lower left arm’ 2.9%).

**Figure 8:**
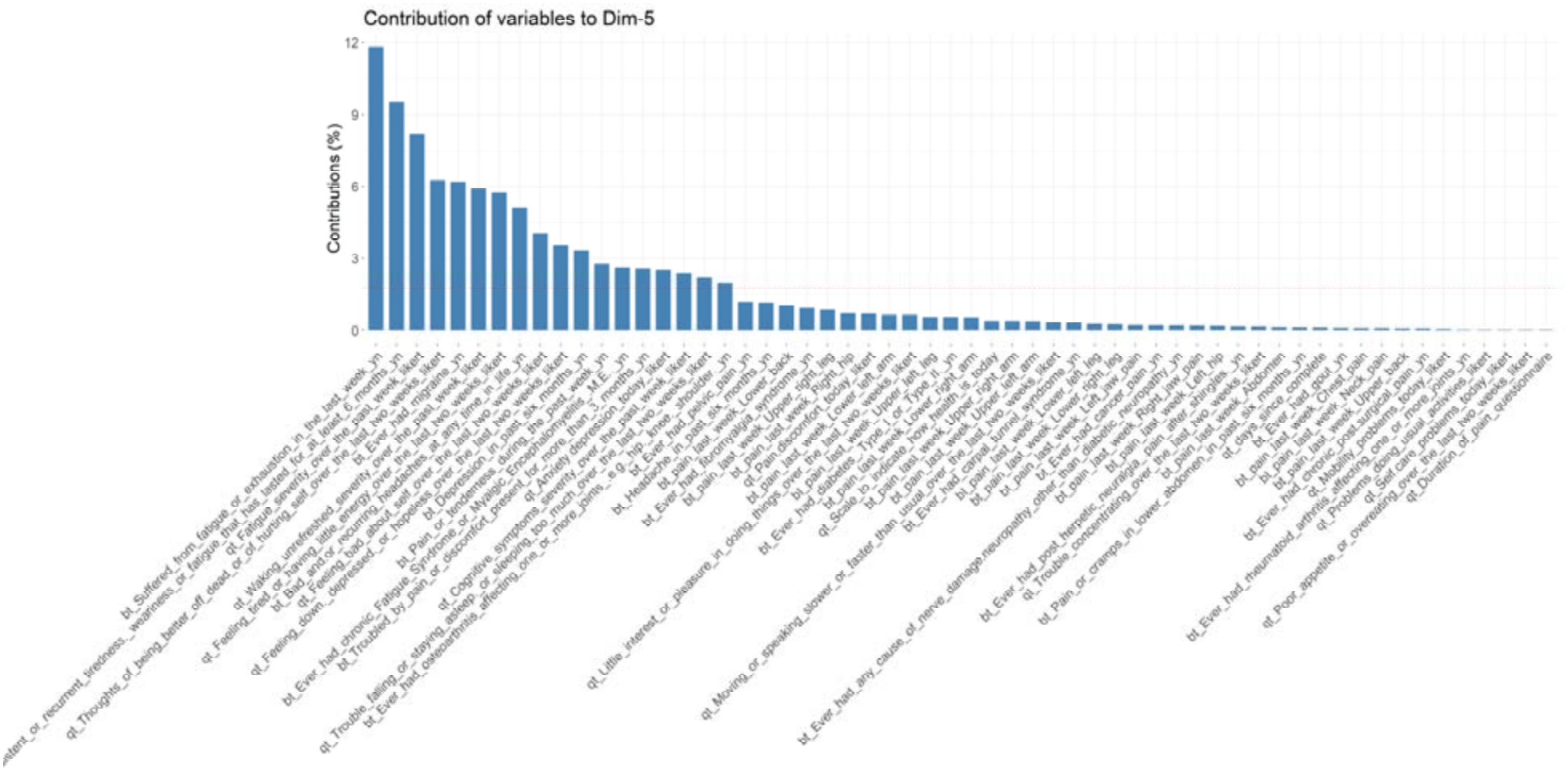
Variable contributions to Dimension 5.

Fatigue and exhaustion contribute most to defining Dimension 5 (‘suffered from fatigue or exhaustion in the last week’ 11.8%, ‘current weariness or fatigue that has lasted for at least 6 months’ 9.53%, ‘fatigue severity over the past week’ 8.19%).

**Figure 9:**
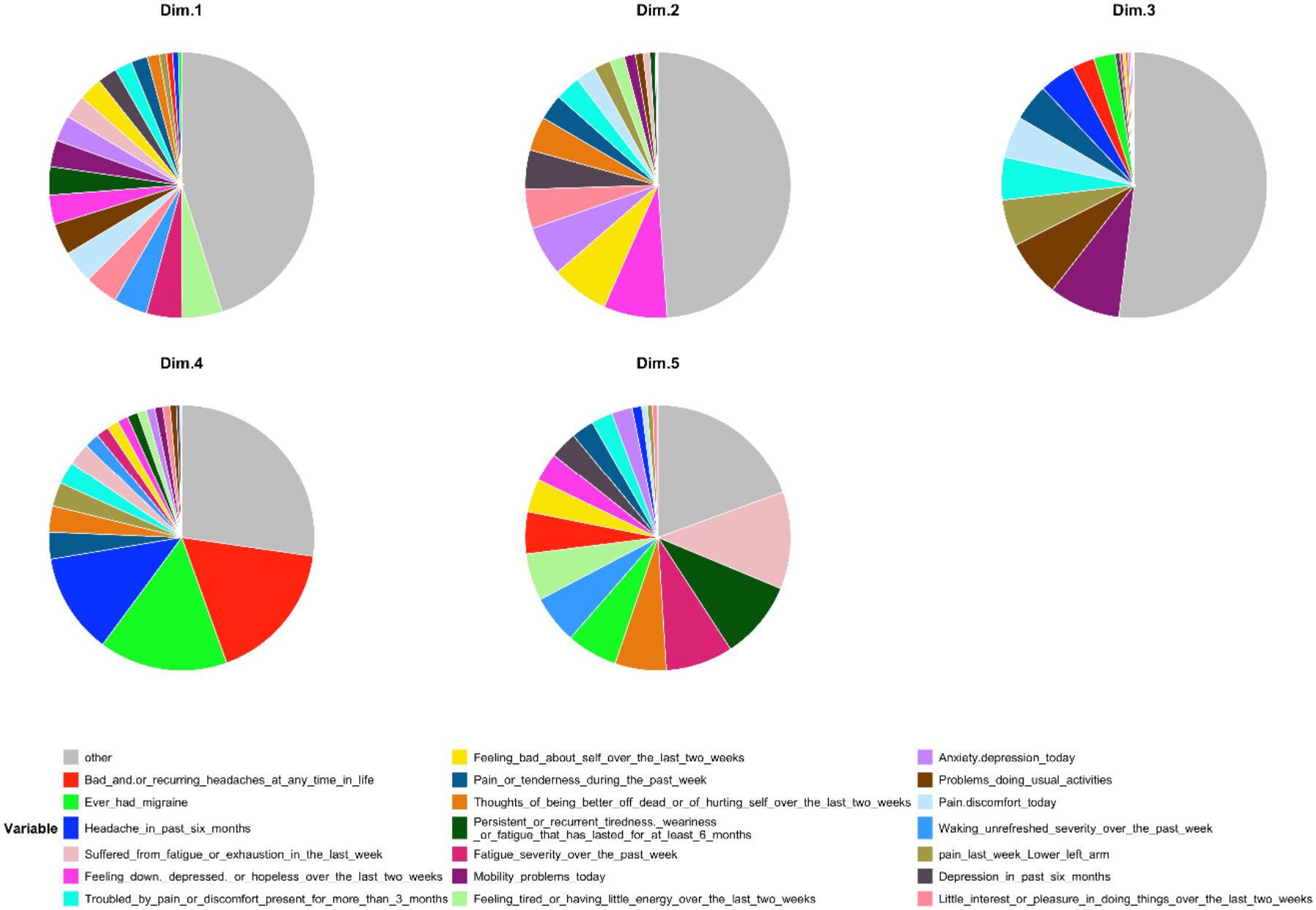
Union of top 5 contributors to Dimension 1-5 and their contributions to Dimensions 1-5. Other = all other contributors (traits).

### Thousands of SNPs significantly associated with various pain and chronic pain traits

We carried out a series of GWAS using REGENIE. Sample sizes, number of SNPs tested, top SNP (SNP with lowest GWAS p value), number of genome wide significant findings and number of nominal SNP findings for each of the 58 analyses are summarized in Table 2.

**Table 2:** summary of GWAS. ‘bt_’ indicates a binary trait, ‘qt_’ a quantitative one. GWS = genome wide significant (p < 5 × 10^−8^), nominal = nominally significant (p < 5 × 10^−6^). N SNPs nominal and GWS refers to SNPs meeting thresholds, no LD pruning applied to summary statistics at this stage.

| **trait** | **participants** | **snps** | **GWS** | **nominal** | **top_snp** | **chr** | **smallest_p** |
|---|---|---|---|---|---|---|---|
| bt_Ever_had_gout_yn | 173087 | 9833733 | 3121 | 6868 | rs74904971 | 4 | 2.84E-110 |
| bt_Ever_had_diabetes_.Type_I_or_Type_II._yn | 173172 | 9833934 | 5958 | 16587 | rs35198068 | 10 | 3.30E-110 |
| bt_Bad_and.or_recurring_headaches_at_any_time_in_life_yn | 173697 | 9834341 | 1587 | 9458 | rs11172113 | 12 | 3.63E-41 |
| qt_Cognitive_symptoms_severity_over_the_past_week_likert | 173804 | 9834221 | 201 | 4059 | rs429358 | 19 | 4.66E-40 |
| bt_Ever_had_rheumatoid_arthritis_affecting_one_or_more_joints_yn | 166105 | 9833694 | 1721 | 6403 | rs35139284 | 6 | 1.95E-29 |
| qt_Duration_of_pain_questionnaire | 173927 | 9834406 | 1931 | 13767 | 19:45413234_GGT_G | 19 | 7.86E-25 |
| bt_Ever_had_migraine_yn | 172817 | 9834029 | 712 | 6323 | rs56304645 | 1 | 1.26E-24 |
| bt_Headache_in_past_six_months_yn | 173801 | 9834279 | 502 | 8624 | rs4759276 | 12 | 4.32E-21 |
| bt_Ever_had_post_herpetic_neuralgia_.pain_after_shingles._yn | 172982 | 9833803 | 2633 | 5687 | rs2523811 | 6 | 2.76E-14 |
| bt_Ever_had_carpal_tunnel_syndrome_yn | 169752 | 9832134 | 280 | 2772 | rs72755233 | 15 | 6.00E-14 |
| bt_Ever_had_osteoarthritis_affecting_one_or_more_joints_.e.g._hip._knee._shoulder._yn | 168078 | 9833607 | 243 | 5323 | rs75621460 | 19 | 9.16E-13 |
| qt_Trouble_falling_or_staying_asleep._or_sleeping_too_much_over_the_last_two_weeks_likert | 173584 | 9834183 | 14 | 3712 | rs113851554 | 2 | 8.17E-12 |
| qt_Feeling_tired_or_having_little_energy_over_the_last_two_weeks_likert | 173505 | 9834160 | 364 | 6626 | rs2502932 | 6 | 8.99E-12 |
| qt_Little_interest_or_pleasure_in_doing_things_over_the_last_two_weeks_likert | 173422 | 9834097 | 20 | 4253 | rs599550 | 18 | 2.60E-10 |
| bt_Pain_or_tenderness_during_the_past_week_yn | 173696 | 9834221 | 48 | 2924 | rs3824235 | 8 | 3.50E-10 |
| qt_Waking_unrefreshed_severity_over_the_past_week_likert | 173797 | 9834385 | 287 | 4811 | rs35717258 | 18 | 4.69E-10 |
| qt_Fatigue_severity_over_the_past_week_likert | 173811 | 9834348 | 137 | 4226 | rs9385327 | 6 | 7.07E-10 |
| qt_Trouble_concentrating_over_the_last_two_weeks_likert | 173624 | 9834167 | 68 | 1883 | rs10114002 | 9 | 7.90E-10 |
| qt_Poor_appetite_or_overeating_over_the_last_two_weeks_likert | 173651 | 9834197 | 53 | 3469 | rs76262922 | 2 | 1.16E-09 |
| qt_Problems_doing_usual_activities_likert | 173927 | 9834406 | 143 | 3968 | rs62100780 | 18 | 1.34E-09 |
| qt_Pain.discomfort_today_likert | 173927 | 9834406 | 112 | 6556 | rs3763317 | 6 | 1.61E-09 |
| qt_Mobility_problems_today_likert | 173927 | 9834406 | 58 | 3844 | rs113059032 | 21 | 1.92E-09 |
| qt_Self.care_problems_today_likert | 173927 | 9834406 | 2 | 1374 | rs111747225 | 2 | 2.06E-09 |
| qt_Feeling_down._depressed._or_hopeless_over_the_last_two_weeks_likert | 173168 | 9834102 | 2 | 1918 | 7:12233848_TAA_T | 7 | 2.89E-09 |
| bt_Suffered_from_fatigue_or_exhaustion_in_the_last_week_yn | 171800 | 9833970 | 25 | 3024 | rs79884389 | 1 | 3.74E-09 |
| bt_pain_last_week_Lower_right_arm | 173927 | 9834406 | 1 | 308 | rs17070213 | 13 | 4.65E-09 |
| bt_Troubled_by_pain_or_discomfort_present_for_more_than_3_months_yn | 173476 | 9834094 | 13 | 4819 | rs11775886 | 8 | 6.71E-09 |
| qt_Thoughts_of_being_better_off_dead_or_of_hurting_self_over_the_last_two_weeks_likert | 172707 | 9834032 | 1 | 1213 | rs61730128 | 19 | 8.27E-09 |
| bt_Persistent_or_recurrent_tiredness._weariness_or_fatigue_that_has_lasted_for_at_least_6_months_yn | 170052 | 9834009 | 18 | 2776 | 9:140256197_TA_T | 9 | 8.55E-09 |
| bt_pain_last_week_Upper_right_leg | 173927 | 9834406 | 2 | 893 | rs145717079 | 20 | 1.15E-08 |
| qt_Scale_to_indicate_how_health_is_today | 173289 | 9834181 | 94 | 3916 | rs10789340 | 1 | 1.36E-08 |
| bt_pain_last_week_Lower_back | 173927 | 9834406 | 2 | 2042 | rs7461812 | 8 | 2.42E-08 |
| bt_Depression_in_past_six_months_yn | 172234 | 9834007 | 1 | 2860 | rs56314695 | 9 | 3.80E-08 |
| qt_days_since_complete | 173927 | 9834406 | 3 | 808 | rs146940152 | 4 | 3.98E-08 |
| qt_Anxiety.depression_today_likert | 173927 | 9834406 | 1 | 3772 | 2:27748992_AT_A | 2 | 4.17E-08 |
| bt_pain_last_week_Upper_left_leg | 173927 | 9834406 | 7 | 991 | rs12607346 | 18 | 4.31E-08 |
| qt_Feeling_bad_about_self_over_the_last_two_weeks_likert | 173139 | 9834066 | 0 | 2931 | rs57484319 | 3 | 5.36E-08 |
| bt_Pain_or_cramps_in_lower_abdomen_in_past_six_months_yn | 173784 | 9834384 | 0 | 1069 | rs72686214 | 1 | 8.32E-08 |
| bt_pain_last_week_Lower_left_leg | 173927 | 9834406 | 0 | 650 | rs72740707 | 15 | 1.07E-07 |
| qt_Moving_or_speaking_slower_or_faster_than_usual_over_the_last_two_weeks_likert | 173538 | 9834289 | 0 | 1037 | 7:12233848_TAA_T | 7 | 1.13E-07 |
| bt_pain_last_week_Upper_left_arm | 173927 | 9834406 | 0 | 1226 | rs9575392 | 13 | 1.18E-07 |
| bt_pain_last_week_Left_hip | 173927 | 9834406 | 0 | 1047 | rs112599662 | 1 | 1.29E-07 |
| bt_pain_last_week_Lower_right_leg | 173927 | 9834406 | 0 | 755 | rs73100320 | 12 | 1.33E-07 |
| bt_pain_last_week_Neck_pain | 173927 | 9834406 | 0 | 2386 | rs377609499 | 3 | 1.40E-07 |
| bt_pain_last_week_Chest_pain | 173927 | 9834406 | 0 | 792 | rs113786843 | 7 | 1.59E-07 |
| bt_Ever_had_cancer_pain_yn | 172446 | 9833888 | 0 | 490 | rs79990420 | 1 | 1.70E-07 |
| bt_Ever_had_pelvic_pain_yn | 171992 | 9833914 | 0 | 1310 | rs4586191 | 11 | 1.99E-07 |
| bt_Ever_had_any_cause_of_nerve_damage.neuropathy_other_than_diabetic_neuropathy_yn | 169470 | 9833384 | 0 | 957 | 4:12110334_CAT_C | 4 | 2.37E-07 |
| bt_pain_last_week_Lower_left_arm | 173927 | 9834406 | 0 | 517 | rs587605349 | 1 | 2.58E-07 |
| bt_pain_last_week_Left_jaw_pain | 173927 | 9834406 | 0 | 560 | rs12829188 | 12 | 2.78E-07 |
| bt_pain_last_week_Right_hip | 173927 | 9834406 | 0 | 1184 | rs487641 | 11 | 2.97E-07 |
| bt_Ever_had_chronic_post.surgical_pain_yn | 172136 | 9834074 | 0 | 864 | 2:22545281_TCAAA_T | 2 | 3.29E-07 |
| bt_pain_last_week_Abdomen | 173927 | 9834406 | 0 | 812 | rs113955109 | 16 | 3.51E-07 |
| bt_pain_last_week_Upper_back | 173927 | 9834406 | 0 | 634 | rs76938628 | 12 | 3.90E-07 |
| bt_Ever_had_chronic_Fatigue_Syndrome_or_Myalgic_Encephalomyelitis_.M.E.._yn | 171667 | 9833115 | 0 | 393 | rs2530596 | 4 | 4.23E-07 |
| bt_pain_last_week_Upper_right_arm | 173927 | 9834406 | 0 | 616 | rs45593734 | 16 | 4.30E-07 |
| bt_pain_last_week_Right_jaw_pain | 173927 | 9834406 | 0 | 341 | rs151023261 | 5 | 6.64E-07 |
| bt_Ever_had_fibromyalgia_syndrome_yn | 169282 | 9833268 | 0 | 380 | rs115640000 | 4 | 9.51E-07 |

### Heritability

LD score regression was carried out to determine SNP-heritability of each of the 58 Experience of Pain question traits. ‘Pain or discomfort today’ was the most heritable individual pain trait (SNP-h^2^ = 0.078 SE = 0.0045). Of 58 traits, all were significantly heritable (Table S3). When Bonferroni correction for 58 tests is applied to SNP-h^2^ confidence intervals, ‘Ever had chronic fatigue syndrome or Myalgic Encephalomyelitis’, ‘Ever had post-herpetic neuralgia’, ‘pain last week upper right arm’, pain last week lower right arm’, ‘pain last week left jaw’, ‘pain last week lower left arm’, ‘ever had cancer pain’, and ‘pain last week right jaw’ are no longer significantly heritable.

### Inter-trait genetic correlations and correlations with other pain traits

Most per-question pain traits were positively significantly genetically correlated with one another (Fig 10). Significant negative genetic correlations are seen between ‘Scale to indicate how health is today’ and all other each-question traits. We also examined genetic correlations between Dimensions 1-5 of EOP and a range of psychiatric and other traits (Fig 11, Table S4), and found Dimension 1 to be significantly positively genetically correlated with a majority of psychiatric, neurodevelopmental, and other pain traits, most notably multisite chronic pain (0.90), chronic overlapping pain conditions (0.84), and migraine (0.99). Correlations with obsessive compulsive disorder, bipolar disorder, schizophrenia, autism spectrum disorder, and endometriosis, while still significant and positive, are comparatively much lower (r_g_: 0.16-0.33, Fig 11).

**Figure 10:**
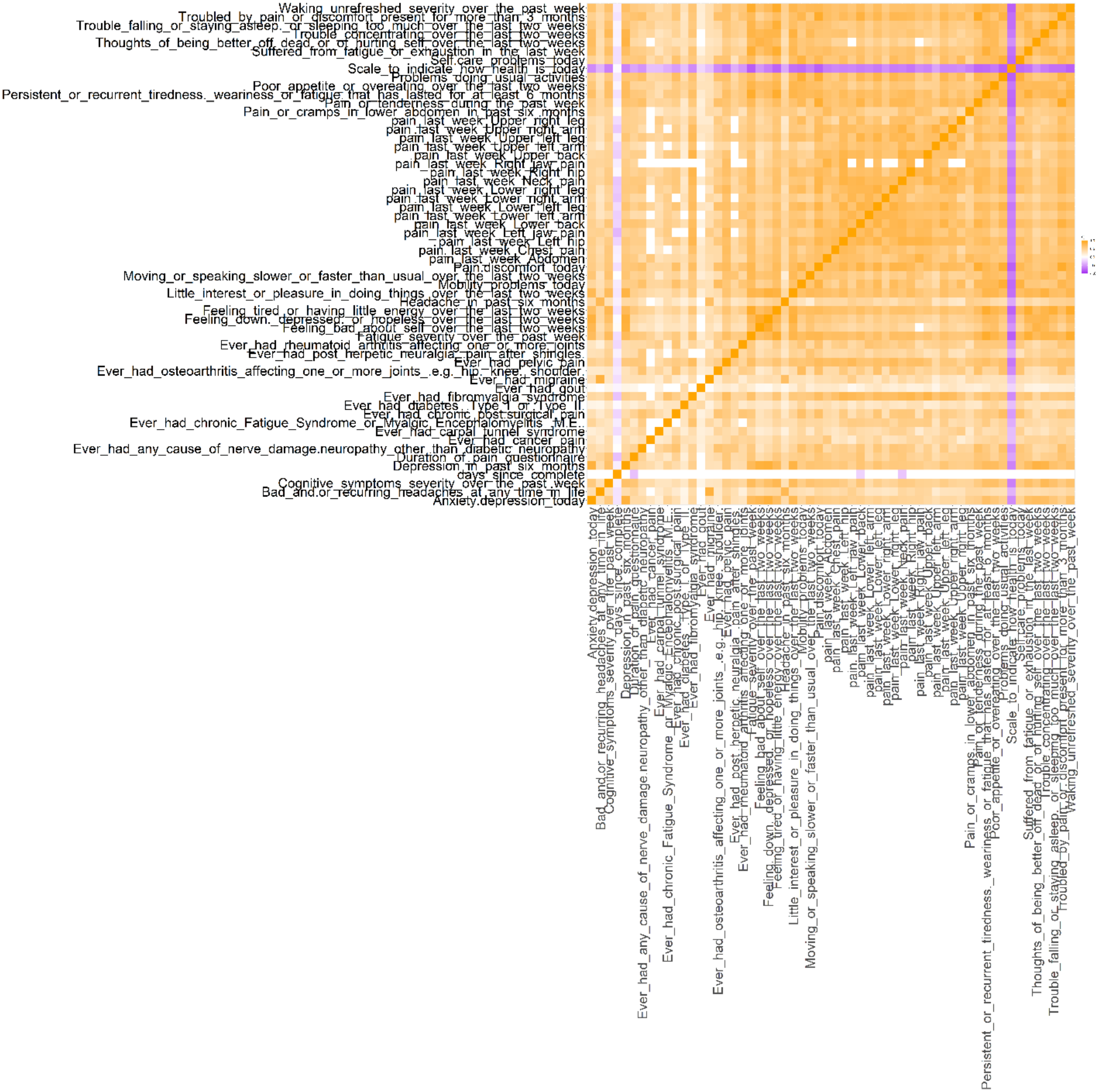
Heatmap of genetic correlations amongst 58 EOP traits (each-question traits).

**Figure 11.**
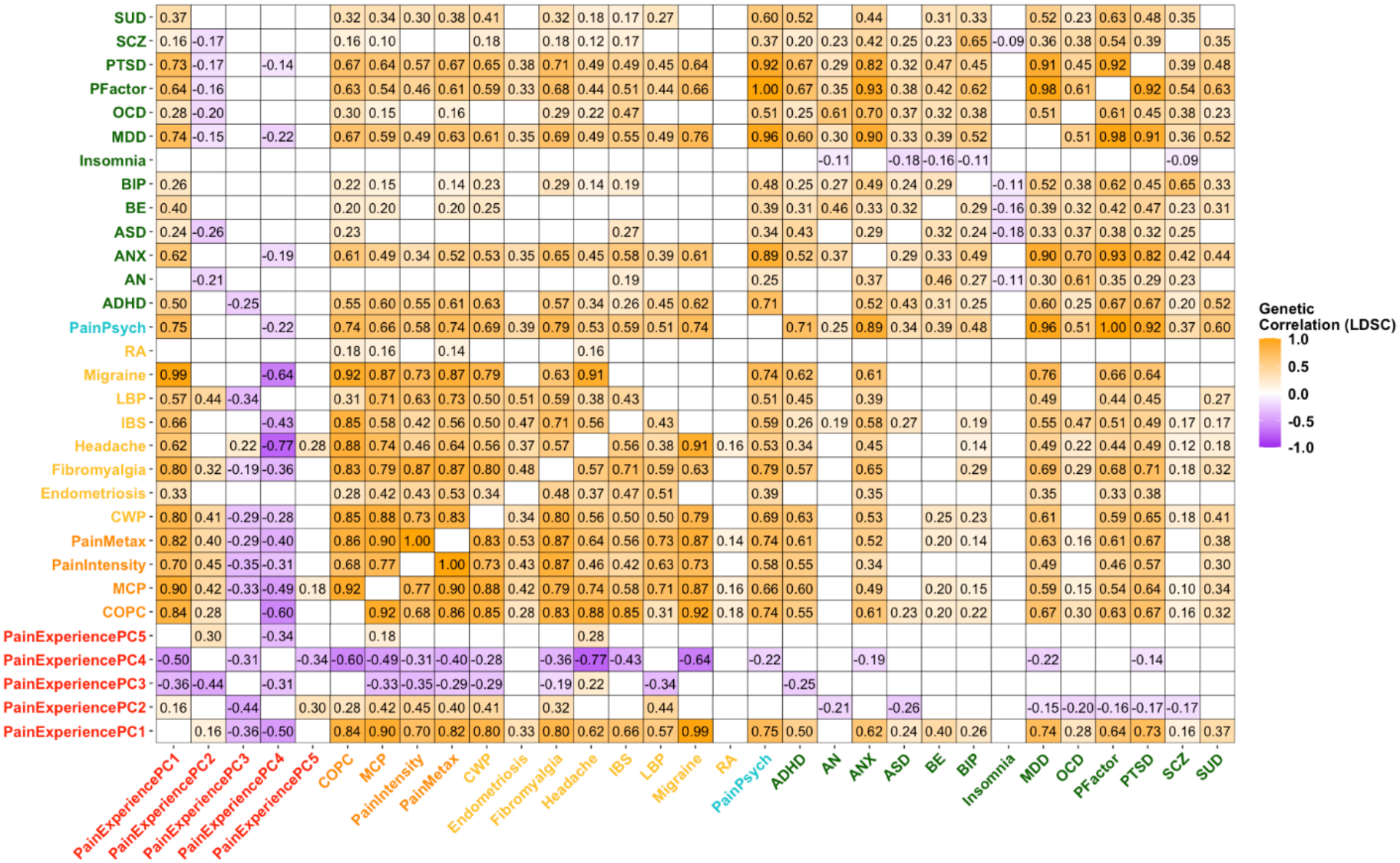
Genetic correlations (rg) from multivariable LDSC. PainExperiencePC1-PC5 = Dimension 1-5. COPC = chronic overlapping pain conditions, MCP = multisite chronic pain, CWP = chronic widespread pain, IBS = irritable bowel syndrome, LBP = low back pain, RA = rheumatoid arthritis, PainPsych = latent pain-psychiatric disorder trait (in submission? Preprint?), ADHD = attention deficit hyperactivity disorder, AN = anorexia nervosa, ANX = generalized anxiety disorder, ASD = autism spectrum disorder, BE = binge eating disorder, BIP = bipolar disorder, MDD = major depressive disorder, OCD = obsessive compulsive disorder, PFactor = Grotzinger et al pan-psychiatric disorder latent factor trait, PTSD = post traumatic stress disorder, SCZ = schizophrenia, SUD = broad addiction risk factor. See Table S4 for trait summary statistic sources and sample sizes.

### Hundreds of genetic variants are significantly associated with Dimension 1

Eight hundred and six SNPs were significantly (p < 5 × 10^−8^) associated with Dimension 1, with peaks on chromosome 9, 18, 5 and 6 (Fig 12). FUMA^30^ SNP2GENE identified eight independent significant SNPs, on chromosomes 6,9,13,and 18. We note FUMA may not be appropriate for multi-ancestry GWAS with 1000Genomes EUR as a reference, so we also performed FUMA SNP2GENE on the European-only ancestry Dimension 1 GWAS output (see Supplement), which identified 7 independent genome-wide significant SNPs, again on chromosomes 6,9,13,18.

**Figure 12.**
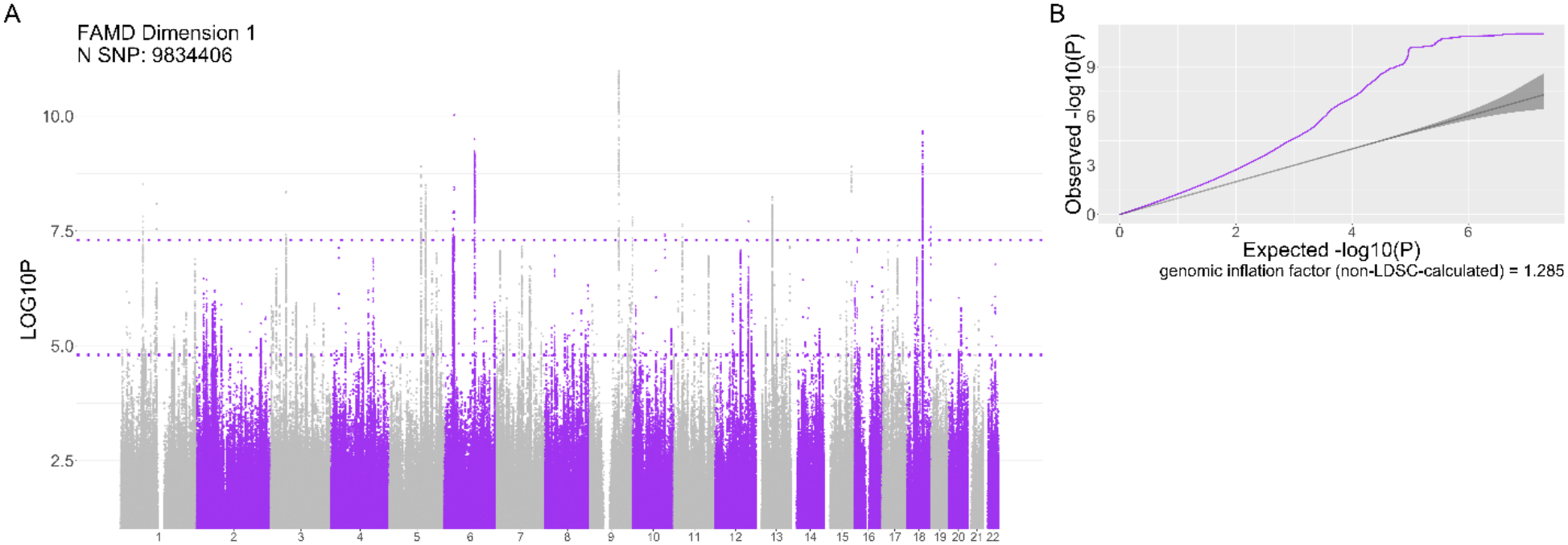
A: Manhattan plot of Dimension 1 GWAS. B: Quantile-quantile plot for Dimension 1 GWAS.

### Dimension 1 is moderately heritable

Linkage disequilibrium score regression (LDSC) was carried out to calculate SNP-heritability of Dimension 1. SNP-h^2^ was estimated at 0.117 (SE = 0.006).

### Genomic inflation factor assessment indicates Dimension 1 to be highly polygenic and Dimension 1 GWAS free of population stratification

Genomic inflation factor calculated without accounting for inflation due to polygenicity (median chi-squared across GWAS / 0.455) = 1.285, LDSC intercept (measure of genomic inflation due to true confounding factors rather than polygenicity) = 1.06 (SE = 0.011). These findings in a large-scale biobank (N > 100,000) indicate minimal inflation due to cryptic relatedness or population stratification, suggesting Dimension 1 is highly polygenic and majority of trait signal is truly polygenic. These results also suggest REGENIE was able to appropriately handle population stratification introduced by the multi-ancestry approach that was not accounted for by covariation of ancestry PCs.

Dimensions 2-5 show reduced heritability compared to Dimension 1 (SNP-h^2^ = 3.89, 3.56, 5.85, 3.11% respectively).

### Four hundred and thirty-nine genes show significant Dimension-1-associated GREX with enrichment in cortex

We applied S-PrediXcan MASHR predictor models for 49 GTEx tissues to Dimension 1 GWAS output to find genetically regulated gene expression (GREX) significantly associated with Dimension 1. We carried out binomial tests of tissue enrichment and applied ‘gprofiler2’ to test for gene pathway enrichment.

We found a total of 439 GREX association results at tissue-wide significance comprised of 66 unique genes (Fig. 13). Genes such as *BSN, GPX1, DCC, STAT6*, and *FAM120A* have been associated with chronic pain traits in previous genetic studies including TWAS and GWAS^9,31,32^.

**Figure 13.**
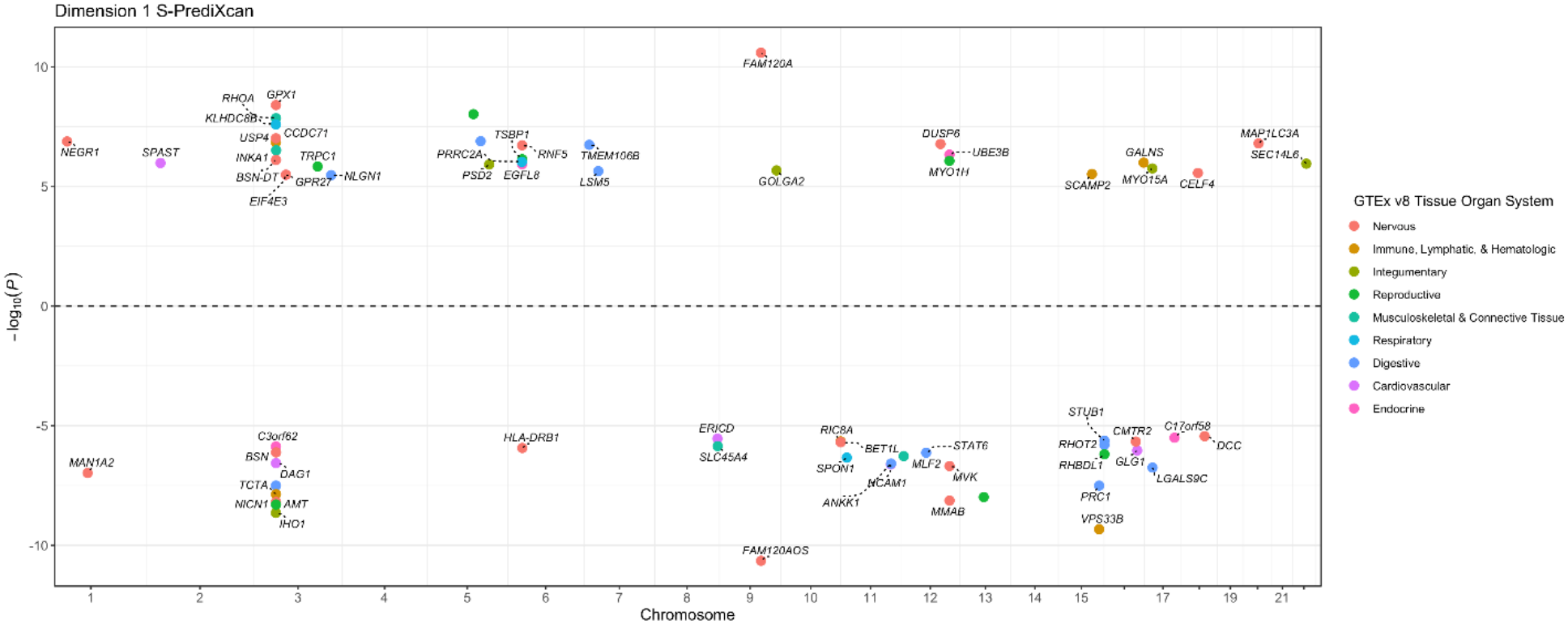
Miami plot of most-significant (lowest p < tissue-specific p value) Dimension-1-GREX associations, color labeled by tissue/organ system. Log10p is transformed (multiplied by −1) when Z is negative (Z < 0 associations are displayed in bottom half of plot).

**Table 3:** most significant S-PrediXcan finding per tissue.

| **gene** | **gene_name** | **zscore** | **pvalue** | **tissue** |
|---|---|---|---|---|
| ENSG00000173421.16 | CCDC36 | -5.4786973 | 4.28E-08 | mashr_Adipose_Subcutaneous |
| ENSG00000188938.15 | FAM120AOS | -5.7640721 | 8.21E-09 | mashr_Adipose_Visceral_Omentum |
| ENSG00000173421.16 | CCDC36 | -5.4461002 | 5.15E-08 | mashr_Adrenal_Gland |
| ENSG00000173421.16 | CCDC36 | -5.6026379 | 2.11E-08 | mashr_Artery_Aorta |
| ENSG00000225399.4 | RP11-3B7.1 | -5.5289958 | 3.22E-08 | mashr_Artery_Coronary |
| ENSG00000225399.4 | RP11-3B7.1 | -5.4925704 | 3.96E-08 | mashr_Artery_Tibial |
| ENSG00000048828.16 | FAM120A | 6.67023849 | 2.55E-11 | mashr_Brain_Amygdala |
| ENSG00000184056.14 | VPS33B | -5.9006066 | 3.62E-09 | mashr_Brain_Anterior_cingulate_cortex_BA24 |
| ENSG00000173421.16 | CCDC36 | -5.4750645 | 4.37E-08 | mashr_Brain_Caudate_basal_ganglia |
| ENSG00000233276.3 | GPX1 | 5.68855694 | 1.28E-08 | mashr_Brain_Cerebellar_Hemisphere |
| ENSG00000188938.15 | FAM120AOS | -6.687758 | 2.27E-11 | mashr_Brain_Cerebellum |
| ENSG00000114316.12 | USP4 | 5.26054192 | 1.44E-07 | mashr_Brain_Cortex |
| ENSG00000233276.3 | GPX1 | 5.76173981 | 8.33E-09 | mashr_Brain_Frontal_Cortex_BA9 |
| ENSG00000173421.16 | CCDC36 | -5.4733997 | 4.41E-08 | mashr_Brain_Hippocampus |
| ENSG00000233276.3 | GPX1 | 5.80698657 | 6.36E-09 | mashr_Brain_Hypothalamus |
| ENSG00000233276.3 | GPX1 | 5.8083264 | 6.31E-09 | mashr_Brain_Nucleus_accumbens_basal_ganglia |
| ENSG00000233276.3 | GPX1 | 5.88767759 | 3.92E-09 | mashr_Brain_Putamen_basal_ganglia |
| ENSG00000233276.3 | GPX1 | 5.62127235 | 1.90E-08 | mashr_Brain_Spinal_cord_cervical_c-1 |
| ENSG00000173421.16 | CCDC36 | -5.4305897 | 5.62E-08 | mashr_Brain_Substantia_nigra |
| ENSG00000225399.4 | RP11-3B7.1 | -5.4486919 | 5.07E-08 | mashr_Breast_Mammary_Tissue |
| ENSG00000173421.16 | CCDC36 | -5.628102 | 1.82E-08 | mashr_Cells_Cultured_fibroblasts |
| ENSG00000145029.13 | NICN1 | 5.59676782 | 2.18E-08 | mashr_Cells_EBV-transformed_lymphocytes |
| ENSG00000188938.15 | FAM120AOS | -5.7275539 | 1.02E-08 | mashr_Colon_Sigmoid |
| ENSG00000188938.15 | FAM120AOS | -6.0566934 | 1.39E-09 | mashr_Colon_Transverse |
| ENSG00000225399.4 | RP11-3B7.1 | -5.5037541 | 3.72E-08 | mashr_Esophagus_Gastroesophageal_Junction |
| ENSG00000188938.15 | FAM120AOS | -6.6697743 | 2.56E-11 | mashr_Esophagus_Mucosa |
| ENSG00000173421.16 | CCDC36 | -5.6270911 | 1.83E-08 | mashr_Esophagus_Muscularis |
| ENSG00000173421.16 | CCDC36 | -5.4661763 | 4.60E-08 | mashr_Heart_Atrial_Appendage |
| ENSG00000225399.4 | RP11-3B7.1 | -5.5061485 | 3.67E-08 | mashr_Heart_Left_Ventricle |
| ENSG00000173421.16 | CCDC36 | -5.455811 | 4.87E-08 | mashr_Kidney_Cortex |
| ENSG00000198901.13 | PRC1 | -5.5333166 | 3.14E-08 | mashr_Liver |
| ENSG00000173421.16 | CCDC36 | -5.6039334 | 2.10E-08 | mashr_Lung |
| ENSG00000145022.4 | TCTA | -5.5117766 | 3.55E-08 | mashr_Minor_Salivary_Gland |
| ENSG00000067560.10 | RHOA | 5.67469765 | 1.39E-08 | mashr_Muscle_Skeletal |
| ENSG00000048828.16 | FAM120A | 6.12466299 | 9.09E-10 | mashr_Nerve_Tibial |
| ENSG00000188938.15 | FAM120AOS | -6.6741741 | 2.49E-11 | mashr_Ovary |
| ENSG00000177352.9 | CCDC71 | 5.33466005 | 9.57E-08 | mashr_Pancreas |
| ENSG00000225399.4 | RP11-3B7.1 | -5.473095 | 4.42E-08 | mashr_Pituitary |
| ENSG00000225399.4 | RP11-3B7.1 | -5.4680352 | 4.55E-08 | mashr_Prostate |
| ENSG00000173421.16 | CCDC36 | -5.9764919 | 2.28E-09 | mashr_Skin_Not_Sun_Exposed_Suprapubic |
| ENSG00000184056.14 | VPS33B | -5.8779113 | 4.15E-09 | mashr_Skin_Sun_Exposed_Lower_leg |
| ENSG00000198901.13 | PRC1 | -5.5302508 | 3.20E-08 | mashr_Small_Intestine_Terminal_Ileum |
| ENSG00000145022.4 | TCTA | -5.676007 | 1.38E-08 | mashr_Spleen |
| ENSG00000173421.16 | CCDC36 | -5.4461002 | 5.15E-08 | mashr_Stomach |
| ENSG00000251574.6 | RP11-6N13.1 | 5.74124861 | 9.40E-09 | mashr_Testis |
| ENSG00000048828.16 | FAM120A | 6.67023849 | 2.55E-11 | mashr_Thyroid |
| ENSG00000225399.4 | RP11-3B7.1 | -5.4459362 | 5.15E-08 | mashr_Uterus |
| ENSG00000145029.13 | NICN1 | -5.8438839 | 5.10E-09 | mashr_Vagina |
| ENSG00000188938.15 | FAM120AOS | -6.620118 | 3.59E-11 | mashr_Whole_Blood |

### Cortex tissue and glutamatergic synapse pathways are enriched for Dimension 1 signal

One tissue, cortex, was significantly enriched for Dimension 1-GREX (binomial p = 0.04), and one tissue showed significantly fewer GREX associations than expected (lung, binomial p = 0.032). Gene pathways significantly enriched for Dimension 1-GREX were KEGG cell adhesion molecule interaction (p = 0.008) and GO:CC glutamatergic synapse (p = 0.049).

**Table 4:** Tissue enrichment.

| **tissue** | **binom.p** | **binom.est** | **actual** | **enrich** |
|---|---|---|---|---|
| mashr_Adipose_Subcutaneous | 0.32295463 | 0.01366743 | 0.02152934 | no |
| mashr_Adipose_Visceral_Omentum | 0.5102787 | 0.02505695 | 0.02135582 | no |
| mashr_Adrenal_Gland | 0.60530697 | 0.02277904 | 0.01980305 | no |
| mashr_Artery_Aorta | 0.4016886 | 0.01366743 | 0.02102671 | no |
| mashr_Artery_Coronary | 0.17034872 | 0.02961276 | 0.02019647 | no |
| mashr_Artery_Tibial | 0.86760274 | 0.01822323 | 0.02121819 | no |
| mashr_Brain_Amygdala | 0.85934802 | 0.01594533 | 0.01858536 | no |
| mashr_Brain_Anterior_cingulate_cortex_BA24 | 0.16349726 | 0.02961276 | 0.01962952 | no |
| mashr_Brain_Caudate_basal_ganglia | 1 | 0.02050114 | 0.02056746 | no |
| mashr_Brain_Cerebellar_Hemisphere | 0.73159766 | 0.01594533 | 0.02004688 | no |
| mashr_Brain_Cerebellum | 0.30627795 | 0.02733485 | 0.02038047 | no |
| **mashr_Brain_Cortex** | 0.04181671 | 0.00683371 | 0.02077839 | yes |
| mashr_Brain_Frontal_Cortex_BA9 | 0.6142455 | 0.01594533 | 0.02050763 | no |
| mashr_Brain_Hippocampus | 1 | 0.01822323 | 0.01965645 | no |
| mashr_Brain_Hypothalamus | 0.73125625 | 0.01594533 | 0.01996012 | no |
| mashr_Brain_Nucleus_accumbens_basal_ganglia | 1 | 0.02050114 | 0.02046574 | no |
| mashr_Brain_Putamen_basal_ganglia | 0.73118552 | 0.01594533 | 0.01994067 | no |
| mashr_Brain_Spinal_cord_cervical_c-1 | 1 | 0.01822323 | 0.01900273 | no |
| mashr_Brain_Substantia_nigra | 0.85913883 | 0.01594533 | 0.0183146 | no |
| mashr_Breast_Mammary_Tissue | 0.7414994 | 0.02277904 | 0.02135582 | no |
| mashr_Cells_Cultured_fibroblasts | 0.23493984 | 0.01138952 | 0.02045976 | no |
| mashr_Cells_EBV-transformed_lymphocytes | 0.85775528 | 0.01822323 | 0.01799896 | no |
| mashr_Colon_Sigmoid | 1 | 0.02050114 | 0.02098333 | no |
| mashr_Colon_Transverse | 0.74078977 | 0.02277904 | 0.0212885 | no |
| mashr_Esophagus_Gastroesophageal_Junction | 0.86704694 | 0.01822323 | 0.0208487 | no |
| mashr_Esophagus_Mucosa | 0.6175278 | 0.01594533 | 0.02135282 | no |
| mashr_Esophagus_Muscularis | 0.74159552 | 0.02277904 | 0.02136479 | no |
| mashr_Heart_Atrial_Appendage | 0.39885321 | 0.01366743 | 0.02047172 | no |
| mashr_Heart_Left_Ventricle | 0.29594003 | 0.01138952 | 0.01927648 | no |
| mashr_Kidney_Cortex | 0.84987273 | 0.01366743 | 0.01613803 | no |
| mashr_Liver | 0.59395988 | 0.01366743 | 0.01850758 | no |
| **mashr_Lung** | 0.03169147 | 0.03872437 | 0.02199757 | lower |
| mashr_Minor_Salivary_Gland | 0.23401294 | 0.01138952 | 0.02019498 | no |
| mashr_Muscle_Skeletal | 1 | 0.01822323 | 0.01957716 | no |
| mashr_Nerve_Tibial | 0.32990222 | 0.02961276 | 0.02250169 | no |
| mashr_Ovary | 0.39363278 | 0.02505695 | 0.01998256 | no |
| mashr_Pancreas | 1 | 0.01822323 | 0.01996461 | no |
| mashr_Pituitary | 0.50999269 | 0.02505695 | 0.02134086 | no |
| mashr_Prostate | 0.7378553 | 0.02277904 | 0.02098632 | no |
| mashr_Skin_Not_Sun_Exposed_Suprapubic | 0.6220627 | 0.02505695 | 0.02187191 | no |
| mashr_Skin_Sun_Exposed_Lower_leg | 0.87097222 | 0.02277904 | 0.02223841 | no |
| mashr_Small_Intestine_Terminal_Ileum | 0.30710019 | 0.02733485 | 0.02043433 | no |
| mashr_Spleen | 0.30836161 | 0.02733485 | 0.02051361 | no |
| mashr_Stomach | 0.1755148 | 0.02961276 | 0.02051959 | no |
| mashr_Testis | 1 | 0.02505695 | 0.02607546 | no |
| mashr_Thyroid | 0.42168067 | 0.02733485 | 0.02243139 | no |
| mashr_Uterus | 0.48844724 | 0.01366743 | 0.01916578 | no |
| mashr_Vagina | 1 | 0.01822323 | 0.01873795 | no |
| mashr_Whole_Blood | 0.10527005 | 0.02961276 | 0.01845372 | no |

### Dimension 1 variants tend to be evolutionarily conserved, under strong negative selection, in coding regions, and associated with super enhancers

**Table 5.** Significant (S-LDSC Enrichment p_FDR_ < 0.05) categories where a SNP annotated with this category contributes more heritability to Dimension 1 than the genome-wide average (binary categories), or where higher values of the category characteristic are associated with higher SNP-heritability (continuous categories). Type = continuous or binary functional S-LDSC category, Prop_SNPs = proportion of SNPs overlapping this category, Prop._h2 = proportion of SNP-heritability explained by SNPs overlapping this category, Enrichment = SNPs/h2, cont_z = Z value for continuous categories (Prop._h2 / Prop._h2_std_error), cont_p = two-sided p value for continuous enrichment Z value. Full results across all 96 standard S-LDSC categories are included in the supplement. Note that negative prop h2 and prop snp values are possible for continuous category indicators, ‘cont_z’ and enrichment p/pfdr should be interpreted alone for this category type.

| **Category** | **Description** | **Type** | **Prop._SNPs** | **Prop._h2** | **Enrichment** | **Cont_Z** | **Enrichment_p** | **Enrichment_p_fdr** |
|---|---|---|---|---|---|---|---|---|
| CpG_Content_50kbL2_0 | proxies mutation rate | Continuous | 0.010 | 0.011 | 1.086 | 59.57 | 0 | 0 |
| Nucleotide_Diversity_10kbL2_0 | reflects mutation rate | Continuous | 4.609 | 3.752 | 0.814 | 38.49 | 0 | 0 |
| GERP.NSL2_0 | GERP++ neutral substitution score (evolutionary constraint) | Continuous | 1.745 | 3.194 | 1.830 | 19.92 | 2.87E-88 | 9.17E-87 |
| MAF_Adj_ASMCL2_0 | MAF-adjusted Ancestral Shared Mutation Count (recent selection) | Continuous | -2.35E-14 | -0.480 | 2.04256E+13 | -9.22 | 2.93E-20 | 7.03E-19 |
| MAF_Adj_LLD_AFRL2_0 | MAF-adjusted level of LD in 1000Genomes African populations | Continuous | 0.003 | -0.280 | -100.089 | -7.19 | 6.35E-13 | 1.22E-11 |
| MAF_Adj_Predicted_Allele_AgeL2_0 | estimated age of derived allele | Continuous | 3.39E-06 | -0.358 | -105608.789 | -5.42 | 5.92E-08 | 8.12E-07 |
| Backgrd_Selection_StatL2_0 | McVicker B statistic - reduction in local neutral genetic diversity due to background selection | Binary | 0.178 | 0.204 | 1.147 | NA | 1.43E-06 | 1.72E-05 |
| Conserved_LindbladTohL2_0 | mammalian evolutionarily conserved genomic regions identified across 29 eutherian mammals | Binary | 0.025 | 0.173 | 7.024 | NA | 4.98E-05 | 0.0005 |
| Conserved_Primate_phastCons46wayL2_0 | primate-specific evolutionarily conserved genomic elements | Binary | 0.019 | 0.174 | 9.056 | NA | 5.21E-05 | 0.0005 |
| H3K9ac_peaks_TrynkaL2_0 | narrow peak summits of the histone acetylation mark H3K9ac | Binary | 0.038 | 0.215 | 5.621 | NA | 0.0001 | 0.0013 |
| Conserved_Mammal_phastCons46wayL2_0 | evolutionarily conserved genomic elements across placental mammals | Binary | 0.021 | 0.151 | 7.061 | NA | 0.0002 | 0.0015 |
| Conserved_Vertebrate_phastCons46wayL2_0 | deeply conserved genomic elements | Binary | 0.029 | 0.164 | 5.565 | NA | 0.0002 | 0.0015 |
| Intron_UCSCL2_0 | UCSC-defined introns | Binary | 0.387 | 0.459 | 1.185 | NA | 0.0022 | 0.0151 |
| Coding_UCSCL2_0 | UCSC-defined coding regions | Binary | 0.014 | 0.073 | 5.125 | NA | 0.0028 | 0.0178 |
| Human_Promoter_Villar_ExACL2_0 | human active liver promoters (from Villar et al. | Binary | 0.002 | 0.028 | 11.350 | NA | 0.0039 | 0.0236 |
| PromoterFlanking_HoffmanL2_0 | promoter-flanking chromatin states predicted across ENCODE cell types | Binary | 0.008 | 0.073 | 8.840 | NA | 0.0045 | 0.0240 |
| SuperEnhancer_HniszL2_0 | super-enhancers | Binary | 0.167 | 0.218 | 1.306 | NA | 0.0044 | 0.0240 |
| GERP.RSsup4L2_0 | variants with GERP++ rejected sub score > 4 | Binary | 0.008 | 0.073 | 8.999 | NA | 0.0069 | 0.0344 |
| H3K9ac_TrynkaL2_0 | Histone acetylation associated with active promoters and enhancers | Binary | 0.125 | 0.249 | 1.987 | NA | 0.0072 | 0.0344 |

Dimensions 2-5 variants showed different patterns in S-LDSC analysis with regard to continuous S-LDSC categories (Table 5, Fig S2), in contrast continuous S-LDSC categories showed agreement amongst Dimensions 1-5 (Table 5, Fig S3).

## Discussion

### Utility and power of dimension-reduction GWAS approach

In complex trait and psychiatric genetics, a dichotomy is often drawn between smaller, deeply-phenotyped cohorts and broader phenotypes in large biobank scale cohorts. Here, we demonstrate the utility of deriving broad phenotypes from large amounts of information, in moderately large cohorts, bridging a gap between these two approaches to genetic study in a way that maximizes power to find trait-relevant variants.

Most traits derived from Experience of Pain questionnaire are significantly heritable, and positively correlated at both phenotypic and genetic level. Dimension 1 appears to be highly polygenic, and trait SNP-heritability is comparable to that of MDD in a recent study with a sample size of > 1 million participants^33^. When we compared power of Dimension 1 GWAS and Multisite Chronic Pain (a sample around twice as large and comparatively homogenous in terms of genetic ancestry), power to find trait associated variants was extremely similar (Table S5, Figure S4).

We find 806 SNPs associated with a broad chronic pain phenotype (Dimension 1), and 439 significant trait-GREX associations across all 49 GTEx tissues, demonstrating increase in power that is gained through aggregating shared genetic effects between many correlated traits.

### Dimension 1 genes and pathways have been previously implicated in chronic pain and pain traits

Many genes and variants identified have been previously highlighted in past GWAS and TWAS (UKB and non-UKB) of chronic pain traits (for example *DCC, ERICD, GPX1*) ^9,10,32^, and in large GWAS of chronic pain related traits and disorders (e.g., *SPAST, CELF4,* fibromyalgia^34^).

*DCC* (deleted in colorectal cancer) has been previously associated with nociplastic low back pain in mice^35^, and GWAS of traits such as multisite chronic pain^9^. Reduced expression of *DCC* was also shown to be protective against pain in animal models of bone cancer pain^36^ and opioid-induced hyperalgesia^37^. In contrast, our S-PrediXcan findings show that increased expression specifically in the nervous system is protective against broad chronic pain (Dimension 1). This suggests genetically-regulated expression of *DCC* in nervous system tissue is fundamentally different from reactive and maladaptive changes, and appropriate *DCC* activity earlier in the life course^38^ reduces risk of chronic pain. Impaired axonogenesis associated with *DCC* has also been previously implicated as a key pathway in chronic overlapping pain conditions^39^. Another example of a gene where increased expression was associated with a protective effect against chronic pain was *MAN1A2* in the nervous system, where previous studies have shown increased expression in immune cells to be causally associated with increased risk of several types of osteoarthritis^40^.

At the pathway (gene set) level, pathways enriched for Dimension 1 genes included cell adhesion molecules, which have been previously linked to pain through their role in coordinating immune cell movement through the body^41^. Cell adhesion molecules have also been previously found in small study to be a biomarker of pain intensity in chronic pain patients^42^.

### Evolutionarily conserved regions under negative selection likely to be functional are disproportionately accounting for Dimension 1 heritability

Heritability of Dimension 1 is over-represented in evolutionarily conserved regions under strong negative selection. This is in line with previous studies that indicate the extreme polygenicity of complex traits is likely due to negative selection^43^. Dimension 1 heritability is also overrepresented in super enhancers, which additionally suggests Dimension 1 to be a trait close to fitness and/or core developmental pathways^44^.

### Comparison with multivariate GWAS approach

Another approach to combining information across many GWAS traits involves using Genomic Structural Equation Modeling (GSEM), where GWAS summary statistics from singular trait GWAS are incorporated in a flexible framework to find SNP associations with derived, latent factors. However, dimension-reduction GWAS works well and is actually preferable to GSEM when finding a path model that successfully converges (a key step in GSEM) is likely impossible, and overall patterns of correlation tend to be positive. This describes the circumstances of the EOP questionnaire, as a model with 58 component GWASs is unlikely to successfully and meaningfully converge, and virtually all variables are positively genetically correlated. Other multivariate GWAS approaches such as MTAG are also likely to be inappropriate when applied across a large number of traits with varying patterns of genetic correlation (even if broadly positive) and sample sizes. MTAG specifically is likely to suffer from rapidly inflating false-discovery rates with 50+ traits included in a run^45^.

### Sleep disturbance, unrefreshing sleep, and fatigue in chronic pain

Dimension 1 loads most significantly just onto pain variables, but onto fatigue and unrefreshing sleep, emphasizing the importance of sleep disturbance in chronic pain. The differences in type of fatigue and exhaustion contributing to Dimensions 1 and 5 also highlight the importance of nuance - fatigue (broader, daily lack of energy) is significantly different from unrefreshing sleep, in terms of time of day for symptom experience, and specific causes and comorbidities, which is reflected in terms of which Dimension they contribute most to in our analyses.

Sleep disturbances, including or resulting in unrefreshing sleep, are common in those with chronic pain^46^, and the relationship between sleep and pain is not fully understood^47^. Many different underlying sleep or other comorbid physical disorders can result in unrefreshing sleep, and may contribute differently to different types of pain (nociplastic, neuropathic, nociceptive)^47^. Past studies have also highlighted the varying importance of different types of fatigue in chronic pain experience, further picking apart fatigue itself and its relationship with chronic pain, not just delineating it from unrefreshing sleep^48^.

In addition to Dimension contributions, our genetic correlation findings also emphasize need for attention to detail regarding sleep, fatigue, and sleep disorders in chronic pain context, as we find insomnia is not significantly genetically correlated with Dimension 1 at all.

## Conclusions

We take advantage of deeply phenotyped cohort to derive a trait that has over-arching relationships across broad chronic pain - SNPs we find are likely to have pleiotropic effects and be relevant across multiple component traits that are captured by Dimension 1. Variants and genes found in this study largely mirror previous findings for broad chronic pain traits from GWAS, including pain intensity and multisite chronic pain. Our findings also highlight need for further study into developmental timing and tissue location of gene expression activity in chronic pain development, such as *DCC* in the cerebellum versus dorsal horn, early in the life course versus later in life and/or in response to physical trauma. We found unrefreshing sleep is a key component of chronic pain, more so and distinctly from general fatigue, with variables describing pain at specific body sites, and migraine and headache related variables contributing to higher Dimensions (4+) that explain less variance in experience of pain overall.

This study should be interpreted with several limitations in mind. Although we perform multiancestry GWAS, the UK Biobank is primarily composed of participants of European genetic ancestry (>80%), and respondents to the Experience of Pain questionnaire were more likely to be European genetic ancestry than the main UK Biobank participant sample. While we show that a dimension-reduction GWAS approaches can successfully uncover variants shared across a broad chronic pain trait, experience of pain overall remains highly complex. While the first dimension in FAMD (Dimension 1) explains 20% of variation across the EOP, and a sharp ‘elbow’ in the FAMD scree plot appears around Dimension 5, a total of 14 additional dimensions show an eigenvalue of > 1. Dimensions 6 onward show top contributors as specific chronic pain conditions (e.g., Dimension 6, chronic post-surgical pain), and chronic pain in specific body sites, suggesting there is a complex underlying structure to chronic pain experience, but that main unifying qualities are captured in Dimensions 1-5.

## Data Availability

GWAS and TWAS summary statistics produced as part of this study are available upon reasonable request to the authors. Upon publication we will make GWAS and TWAS summary statistics available for download on Zenodo. Access to individual-level UK Biobank data is available upon successful application to UK Biobank by bona-fide academic researchers. Software and reference datasets are available at the references URLs.

https://github.com/bulik/LDSC

https://github.com/cbiit/ldsc

https://github.com/meyer-lab-cshl/plinkQC

https://zenodo.org/records/7768714

https://www.internationalgenome.org/data/

https://www.ukbiobank.ac.uk/use-our-data/apply-for-access/

## References

1. Zhu, M., Zhang, J., Liang, D., Qiu, J., Fu, Y., Zeng, Z., Han, J., Zheng, J., and Lin, L. (2025). Global and regional trends and projections of chronic pain from 1990 to 2035: Analyses based on global burden of diseases study 2019. Br J Pain 19, 125–137. 10.1177/20494637241310697.

2. Dowell, D. (2022). CDC Clinical Practice Guideline for Prescribing Opioids for Pain — United States, 2022. MMWR Recomm Rep 71. 10.15585/mmwr.rr7103a1.

3. Products - Data Briefs - Number 518 - November 2024 (2024). 10.15620/cdc/169630.

4. Treede, R.-D., Rief, W., Barke, A., Aziz, Q., Bennett, M.I., Benoliel, R., Cohen, M., Evers, S., Finnerup, N.B., First, M.B., et al. (2019). Chronic pain as a symptom or a disease: the IASP Classification of Chronic Pain for the International Classification of Diseases (ICD-11). Pain 160, 19–27. 10.1097/j.pain.0000000000001384.

5. Nicholas, M., Vlaeyen, J.W.S., Rief, W., Barke, A., Aziz, Q., Benoliel, R., Cohen, M., Evers, S., Giamberardino, M.A., Goebel, A., et al. (2019). The IASP classification of chronic pain for ICD-11: chronic primary pain. Pain 160, 28–37. 10.1097/j.pain.0000000000001390.

6. Raja, S.N., Carr, D.B., Cohen, M., Finnerup, N.B., Flor, H., Gibson, S., Keefe, F., Mogil, J.S., Ringkamp, M., Sluka, K.A., et al. (2020). The Revised IASP definition of pain: concepts, challenges, and compromises. Pain 161, 1976–1982. 10.1097/j.pain.0000000000001939.

7. Hassett, A.L., Whibley, D., Kratz, A., and Williams, D.A. (2020). Measures for the Assessment of Pain in Adults. Arthritis Care & Research 72, 342–357. 10.1002/acr.24222.

8. Fillingim, R.B., Loeser, J.D., Baron, R., and Edwards, R.R. (2016). Assessment of Chronic Pain: Domains, Methods, and Mechanisms. The Journal of Pain 17, T10–T20. 10.1016/j.jpain.2015.08.010.

9. Johnston, K.J.A., Adams, M.J., Nicholl, B.I., Ward, J., Strawbridge, R.J., Ferguson, A., McIntosh, A.M., Bailey, M.E.S., and Smith, D.J. (2019). Genome-wide association study of multisite chronic pain in UK Biobank. PLOS Genetics 15, e1008164. 10.1371/journal.pgen.1008164.

10. Toikumo, S., Vickers-Smith, R., Jinwala, Z., Xu, H., Saini, D., Hartwell, E., Venegas, M.P., Sullivan, K.A., Xu, K., Jacobson, D.A., et al. (2023). The genetic architecture of pain intensity in a sample of 598,339 U.S. veterans. Preprint at medRxiv, 10.1101/2023.03.09.23286958 10.1101/2023.03.09.23286958.

11. Tsepilov, Y.A., Freidin, M.B., Shadrina, A.S., Sharapov, S.Z., Elgaeva, E.E., Zundert, J. van, Karssen, L.С., Suri, P., Williams, F.M.K., and Aulchenko, Y.S. (2020). Analysis of genetically independent phenotypes identifies shared genetic factors associated with chronic musculoskeletal pain conditions. Commun Biol 3, 329. 10.1038/s42003-020-1051-9.

12. Rahman, M.S., Winsvold, B.S., Chavez Chavez, S.O., Børte, S., Tsepilov, Y.A., Sharapov, S.Z., Hunt All-In Pain, Aulchenko, Y.S., Hagen, K., Fors, E.A., et al. (2021). Genome-wide association study identifies *RNF123* locus as associated with chronic widespread musculoskeletal pain. Ann Rheum Dis 80, 1227–1235. 10.1136/annrheumdis-2020-219624.

13. Sudlow, C., Gallacher, J., Allen, N., Beral, V., Burton, P., Danesh, J., Downey, P., Elliott, P., Green, J., Landray, M., et al. (2015). UK Biobank: An Open Access Resource for Identifying the Causes of a Wide Range of Complex Diseases of Middle and Old Age. PLoS Med 12, e1001779. 10.1371/journal.pmed.1001779.

14. Bycroft, C., Freeman, C., Petkova, D., Band, G., Elliott, L.T., Sharp, K., Motyer, A., Vukcevic, D., Delaneau, O., O’Connell, J., et al. (2018). The UK Biobank resource with deep phenotyping and genomic data. Nature 562, 203–209. 10.1038/s41586-018-0579-z.

15. Yano, K., Morinaka, Y., Wang, F., Huang, P., Takehara, S., Hirai, T., Ito, A., Koketsu, E., Kawamura, M., Kotake, K., et al. (2019). GWAS with principal component analysis identifies a gene comprehensively controlling rice architecture. Proceedings of the National Academy of Sciences 116, 21262–21267. 10.1073/pnas.1904964116.

16. Vargas, G., Schenkel, F.S., Brito, L.F., Neves, H.H. de R., Munari, D.P., de. Albuquerque, L.G., and Carvalheiro, R. (2020). Genomic regions associated with principal components for growth, visual score and reproductive traits in Nellore cattle. Livestock Science 233, 103936. 10.1016/j.livsci.2020.103936.

17. Mbatchou, J., Barnard, L., Backman, J., Marcketta, A., Kosmicki, J.A., Ziyatdinov, A., Benner, C., O’Dushlaine, C., Barber, M., Boutkov, B., et al. (2021). Computationally efficient whole-genome regression for quantitative and binary traits. Nat Genet 53, 1097–1103. 10.1038/s41588-021-00870-7.

18. UKBB Analysis - regenie https://rgcgithub.github.io/regenie/recommendations/.

19. GitHub - meyer-lab-cshl/plinkQC: R package for quality control of plink genetic datasets · GitHub https://github.com/meyer-lab-cshl/plinkqc.

20. Syed, M., Walter, C., and Meyer, H.V. (2025). plinkQC: An Integrated Tool for Ancestry Inference, Sample Selection, and Quality Control in Population Genetics. Preprint at bioRxiv, 10.1101/2025.11.25.690541 10.1101/2025.11.25.690541.

21. GitHub - bulik/ldsc: LD Score Regression (LDSC) · GitHub https://github.com/bulik/LDSC.

22. Grotzinger, A.D., Rhemtulla, M., de Vlaming, R., Ritchie, S.J., Mallard, T.T., Hill, W.D., Ip, H.F., Marioni, R.E., McIntosh, A.M., Deary, I.J., et al. (2019). Genomic structural equation modelling provides insights into the multivariate genetic architecture of complex traits. Nat Hum Behav 3, 513–525. 10.1038/s41562-019-0566-x.

23. GTEx v8 models on eQTL and sQTL | PredictDB https://predictdb.org/post/2021/07/21/gtex-v8-models-on-eqtl-and-sqtl/.

24. hakyimlab/MetaXcan (2026). (hakyimlab).

25. Finucane, H.K., Bulik-Sullivan, B., Gusev, A., Trynka, G., Reshef, Y., Loh, P.-R., Anttila, V., Xu, H., Zang, C., Farh, K., et al. (2015). Partitioning heritability by functional annotation using genome-wide association summary statistics. Nat Genet 47, 1228–1235. 10.1038/ng.3404.

26. CBIIT/ldsc (2026). (Center for Biomedical Informatics and Information Technology (CBIIT)).

27. Bulik-Sullivan, B., Finucane, H.K., Anttila, V., Gusev, A., Day, F.R., Loh, P.-R., Duncan, L., Perry, J.R.B., Patterson, N., Robinson, E.B., et al. (2015). An atlas of genetic correlations across human diseases and traits. Nat Genet 47, 1236–1241. 10.1038/ng.3406.

28. Bulik-Sullivan, B.K., Loh, P.-R., Finucane, H.K., Ripke, S., Yang, J., Patterson, N., Daly, M.J., Price, A.L., and Neale, B.M. (2015). LD Score regression distinguishes confounding from polygenicity in genome-wide association studies. Nat Genet 47, 291–295. 10.1038/ng.3211.

29. Phase 3 | IGSR data collection https://www.internationalgenome.org/data-portal/data-collection/phase3.

30. Watanabe, K., Taskesen, E., van Bochoven, A., and Posthuma, D. (2017). Functional mapping and annotation of genetic associations with FUMA. Nat Commun 8, 1826. 10.1038/s41467-017-01261-5.

31. Toikumo, S., Vickers-Smith, R., Jinwala, Z., Xu, H., Saini, D., Hartwell, E.E., Pavicic, M., Sullivan, K.A., Xu, K., Jacobson, D.A., et al. (2024). A multi-ancestry genetic study of pain intensity in 598,339 veterans. Nat Med 30, 1075–1084. 10.1038/s41591-024-02839-5.

32. Johnston, K.J.A., Cote, A.C., Hicks, E., Johnson, J., and Huckins, L.M. (2023). Genetically Regulated Gene Expression in the Brain Associated With Chronic Pain: Relationships With Clinical Traits and Potential for Drug Repurposing. Biological Psychiatry. 10.1016/j.biopsych.2023.08.023.

33. Levey, D.F., Stein, M.B., Wendt, F.R., Pathak, G.A., Zhou, H., Aslan, M., Quaden, R., Harrington, K.M., Nuñez, Y.Z., Overstreet, C., et al. (2021). Bi-ancestral depression GWAS in the Million Veteran Program and meta-analysis in >1.2 million individuals highlight new therapeutic directions. Nat Neurosci 24, 954–963. 10.1038/s41593-021-00860-2.

34. Kerrebijn, I., Bjornsdottir, G., Arbabi, K., Urpa, L., Haapaniemi, H., Thorleifsson, G., Stefansdottir, L., Frangakis, S., Valliere, J., Kunorozva, L., et al. (2026). The genetic architecture of fibromyalgia across 2.5 million individuals. Nat Med 32, 3060–3070. 10.1038/s41591-026-04492-6.

35. Pan, D., Shen, M., Abatan, E., Zheng, J., Nasser, P., Laudier, D.M., Kong, C., Yan, L., Qiu, Z., Iatridis, J.C., et al. (2026). Dorsal horn DCC amplification loop induced by endplate osteoclasts generates chronic nociplastic low back pain in male mice. Nat Commun 17, 8631. 10.1038/s41467-026-75423-9.

36. Gong, Z., Zhang, Y., Wang, W., Li, X., Wang, K., You, X., and Wu, J. (2024). Netrin-1 Role in Nociceptive Neuron Sprouting through Activation of DCC Signaling in a Rat Model of Bone Cancer Pain. J. Integr. Neurosci. 23. 10.31083/j.jin2303047.

37. Liang, D.-Y., Zheng, M., Sun, Y., Sahbaie, P., Low, S.A., Peltz, G., Scherrer, G., Flores, C., and Clark, J.D. (2014). The Netrin-1 receptor DCC is a regulator of maladaptive responses to chronic morphine administration. BMC Genomics 15, 345. 10.1186/1471-2164-15-345.

38. Hernandez-Morato, I., Koss, S., Honzel, E., and Pitman, M.J. (2024). Netrin-1 As A Neural Guidance Protein In Development And Reinnervation Of The Larynx. Ann Anat 254, 152247. 10.1016/j.aanat.2024.152247.

39. Khoury, S., Parisien, M., Thompson, S.J., Vachon-Presseau, E., Roy, M., Martinsen, A.E., Winsvold, B.S., HUNT All-In Pain, Mundal, I.P., Zwart, J.-A., et al. (2022). Genome-wide analysis identifies impaired axonogenesis in chronic overlapping pain conditions. Brain 145, 1111–1123. 10.1093/brain/awab359.

40. Zhou, X.-Y., Liu, F.-Y., Zhang, Y., Lei, C.-X., Tang, B.-J., Liu, Z.-H., Zhao, H.-J., Chen, J.-Q., Zhang, X.-Y., Wang, Z.-H., et al. (2026). Single-cell expression quantitative trait loci-based Mendelian randomization identifies MAN1A2 in naive CD4+ T cells as a candidate therapeutic target for osteoarthritis. Exp Gerontol 223, 113251. 10.1016/j.exger.2026.113251.

41. Adhesion Molecules: The Path to a New Understanding of Acute Inflammation 10.1152/physiologyonline.2000.15.3.107.

42. Luchting, B., Hinske, L.C.G., Rachinger-Adam, B., Celi, L.A., Kreth, S., and Azad, S.C. (2017). Soluble intercellular adhesion molecule-1: a potential biomarker for pain intensity in chronic pain patients. Biomark Med 11, 265–276. 10.2217/bmm-2016-0246.

43. Extreme Polygenicity of Complex Traits Is Explained by Negative Selection: The American Journal of Human Genetics https://www.cell.com/ajhg/fulltext/S0002-9297(19)30266-6?_returnURL=https%3A%2F%2Flinkinghub.elsevier.com%2Fretrieve%2Fpii%2FS0002929719302666%3Fshowall%3Dtrue.

44. Hujoel, M.L.A., Gazal, S., Hormozdiari, F., van de Geijn, B., and Price, A.L. (2019). Disease Heritability Enrichment of Regulatory Elements Is Concentrated in Elements with Ancient Sequence Age and Conserved Function across Species. The American Journal of Human Genetics 104, 611–624. 10.1016/j.ajhg.2019.02.008.

45. Turley, P., Walters, R.K., Maghzian, O., Okbay, A., Lee, J.J., Fontana, M.A., Nguyen-Viet, T.A., Wedow, R., Zacher, M., Furlotte, N.A., et al. (2018). Multi-trait analysis of genome-wide association summary statistics using MTAG. Nat Genet 50, 229–237. 10.1038/s41588-017-0009-4.

46. Chronic pain management and sleep disorders: Cell Reports Medicine https://www.cell.com/cell-reports-medicine/fulltext/S2666-3791(24)00491-9.

47. Kelleher, E.M., Wall, A., Seymour, B., and Irani, A. (2026). Why sleep matters in chronic pain: evidence across the lifespan. eBioMedicine 125, 106158. 10.1016/j.ebiom.2026.106158.

48. All Fatigue is Not Created Equal : The Clinical Journal of Pain Ovid. 10.1097/AJP.0000000000000391.

