## Supplementary Information for "Characterizing the genetics of complex chronic pain profiles: dimension-reduction genome wide association in the UK Biobank Experience of Pain questionnaire"

### Traits taken forward for GWAS

| label | derived | notes | N | Ncase | Ncontrol | case proportion |
| --- | --- | --- | --- | --- | --- | --- |
| bt_Ever_had_osteoarthritis_affecting_one_or_more_joints_.e.g._hip._knee._shoulder._yn | 0 | | 168078 | 52147 | 115931 | 0.310254763 |
| bt_Ever_had_rheumatoid_arthritis_affecting_one_or_more_joints_yn | 0 | | 166105 | 11615 | 154490 | 0.069925649 |
| bt_Ever_had_cancer_pain_yn | 0 | | 172446 | 4656 | 167790 | 0.026999756 |
| bt_Ever_had_carpal_tunnel_syndrome_yn | 0 | | 169752 | 15326 | 154426 | 0.090284651 |
| bt_Ever_had_chronic_post.surgical_pain_yn | 0 | | 172136 | 6922 | 165214 | 0.04021239 |
| bt_Ever_had_diabetes_.Type_I_or_Type_II._yn | 0 | | 173172 | 11492 | 161680 | 0.066361767 |
| bt_Ever_had_any_cause_of_nerve_damage.neuropathy_other_than_diabetic_neuropathy_yn | 0 | | 169470 | 18016 | 151454 | 0.106307901 |
| bt_Ever_had_fibromyalgia_syndrome_yn | 0 | | 169281 | 3202 | 166079 | 0.018915295 |
| bt_Ever_had_chronic_Fatigue_Syndrome_or_Myalgic_Encephalomyelitis_.M.E.._yn | 0 | | 171667 | 2847 | 168820 | 0.016584434 |
| bt_Ever_had_gout_yn | 0 | | 173087 | 12045 | 161042 | 0.069589282 |
| bt_Ever_had_migraine_yn | 0 | | 172817 | 33864 | 138953 | 0.195952944 |
| bt_Ever_had_pelvic_pain_yn | 0 | | 171992 | 11947 | 160045 | 0.069462533 |
| bt_Ever_had_post_herpetic_neuralgia_.pain_after_shingles._yn | 0 | | 172982 | 6685 | 166297 | 0.038645639 |
| bt_Troubled_by_pain_or_discomfort_present_for_more_than_3_months_yn | 0 | | 173476 | 98531 | 74945 | 0.567980585 |
| bt_Pain_or_tenderness_during_the_past_week_yn | 0 | | 173696 | 108206 | 65490 | 0.622961957 |
| bt_Pain_or_cramps_in_lower_abdomen_in_past_six_months_yn | 0 | | 173784 | 30815 | 142969 | 0.17731782 |
| bt_Depression_in_past_six_months_yn | 0 | | 172234 | 24581 | 147653 | 0.142718627 |
| bt_Headache_in_past_six_months_yn | 0 | | 173801 | 59076 | 114725 | 0.339905984 |
| bt_Bad_and.or_recurring_headaches_at_any_time_in_life_yn | 0 | | 173697 | 58293 | 115404 | 0.335601651 |
| bt_Persistent_or_recurrent_tiredness._weariness_or_fatigue_that_has_lasted_for_at_least_6_months_yn | 0 | | 170052 | 37718 | 132334 | 0.221802743 |
| bt_Suffered_from_fatigue_or_exhaustion_in_the_last_week_yn | 0 | | 171800 | 58252 | 113548 | 0.339068685 |
| bt_pain_last_week_Upper_left_arm | 1 | dummy coded from 'pain last week' | 173927 | 6101 | 167826 | 0.035077935 |
| bt_pain_last_week_Upper_right_arm | 1 | dummy coded from 'pain last week' | 173927 | 7667 | 166260 | 0.044081712 |
| bt_pain_last_week_Lower_left_arm | 1 | dummy coded from 'pain last week' | 173927 | 3626 | 170301 | 0.020847827 |
| bt_pain_last_week_Lower_right_arm | 1 | dummy coded from 'pain last week' | 173927 | 4660 | 169267 | 0.02679285 |
| bt_pain_last_week_Left_hip | 1 | dummy coded from 'pain last week' | 173927 | 8976 | 164951 | 0.051607858 |

| | | | | | | |
|---|---|---|---|---|---|---|
| bt_pain_last_week_Right_hip | 1 | dummy coded from 'pain last week' | 173927 | 13593 | 160334 | 0.078153478 |
| bt_pain_last_week_Upper_left_leg | 1 | dummy coded from 'pain last week' | 173927 | 8841 | 165086 | 0.050831671 |
| bt_pain_last_week_Upper_right_leg | 1 | dummy coded from 'pain last week' | 173927 | 11675 | 162252 | 0.067125863 |
| bt_pain_last_week_Lower_left_leg | 1 | dummy coded from 'pain last week' | 173927 | 9968 | 163959 | 0.057311401 |
| bt_pain_last_week_Lower_right_leg | 1 | dummy coded from 'pain last week' | 173927 | 11482 | 162445 | 0.066016202 |
| bt_pain_last_week_Left_jaw_pain | 1 | dummy coded from 'pain last week' | 173927 | 1768 | 172159 | 0.010165184 |
| bt_pain_last_week_Right_jaw_pain | 1 | dummy coded from 'pain last week' | 173927 | 1873 | 172054 | 0.010768886 |
| bt_pain_last_week_Chest_pain | 1 | dummy coded from 'pain last week' | 173927 | 3789 | 170138 | 0.021785002 |
| bt_pain_last_week_Abdomen | 1 | dummy coded from 'pain last week' | 173927 | 6704 | 167223 | 0.038544907 |
| bt_pain_last_week_Neck_pain | 1 | dummy coded from 'pain last week' | 173927 | 20490 | 153437 | 0.117808046 |
| bt_pain_last_week_Upper_back | 1 | dummy coded from 'pain last week' | 173927 | 9185 | 164742 | 0.052809512 |
| bt_pain_last_week_Lower_back | 1 | dummy coded from 'pain last week' | 173927 | 32203 | 141724 | 0.185152392 |
| qt_Duration_of_pain_questionnaire | 0 | | 173927 | NA | NA | NA |
| qt_Fatigue_severity_over_the_past_week_likert | 0 | | 173811 | NA | NA | NA |
| qt_Waking_unrefreshed_severity_over_the_past_week_likert | 0 | | 173797 | NA | NA | NA |
| qt_Cognitive_symptoms_severity_over_the_past_week_likert | 0 | | 173804 | NA | NA | NA |
| qt_Mobility_problems_today_likert | 0 | | 173927 | NA | NA | NA |
| qt_Self.care_problems_today_likert | 0 | | 173927 | NA | NA | NA |
| qt_Problems_doing_usual_activities_likert | 0 | | 173927 | NA | NA | NA |
| qt_Pain.discomfort_today_likert | 0 | | 173927 | NA | NA | NA |
| qt_Anxiety.depression_today_likert | 0 | | 173927 | NA | NA | NA |
| qt_Scale_to_indicate_how_health_is_today | 0 | | 173289 | NA | NA | NA |

| | | | | | | |
|---|---|---|---|---|---|---|
| qt_Little_interest_or_pleasure_in_doing_things_over_the_last_two_weeks_likert | 0 | | 173422 | NA | NA | NA |
| qt_Feeling_down._depressed._or_hopeless_over_the_last_two_weeks_likert | 0 | | 173168 | NA | NA | NA |
| qt_Trouble_falling_or_staying_asleep._or_sleeping_too_much_over_the_last_two_weeks_likert | 0 | | 173584 | NA | NA | NA |
| qt_Feeling_tired_or_having_little_energy_over_the_last_two_weeks_likert | 0 | | 173505 | NA | NA | NA |
| qt_Poor_appetite_or_overeating_over_the_last_two_weeks_likert | 0 | | 173651 | NA | NA | NA |
| qt_Feeling_bad_about_self_over_the_last_two_weeks_likert | 0 | | 173139 | NA | NA | NA |
| qt_Trouble_concentrating_over_the_last_two_weeks_likert | 0 | | 173624 | NA | NA | NA |
| qt_Moving_or_speaking_slower_or_faster_than_usual_over_the_last_two_weeks_likert | 0 | | 173538 | NA | NA | NA |
| qt_Thoughts_of_being_better_off_dead_or_of_hurting_self_over_the_last_two_weeks_likert | 0 | | 172707 | NA | NA | NA |
| qt_days_since_complete | 1 | | 173927 | NA | NA | NA |
| Dim1 | 1 | | 173927 | NA | NA | NA |
| Dim2 | 1 | | 173927 | NA | NA | NA |
| Dim3 | 1 | | 173927 | NA | NA | NA |
| Dim4 | 1 | | 173927 | NA | NA | NA |
| Dim5 | 1 | | 173927 | NA | NA | NA |
| Dim6 | 1 | | 173927 | NA | NA | NA |
| Dim7 | 1 | | 173927 | NA | NA | NA |
| Dim8 | 1 | | 173927 | NA | NA | NA |
| Dim9 | 1 | | 173927 | NA | NA | NA |
| Dim10 | 1 | | 173927 | NA | NA | NA |
| Dim11 | 1 | | 173927 | NA | NA | NA |
| Dim12 | 1 | | 173927 | NA | NA | NA |
| Dim13 | 1 | | 173927 | NA | NA | NA |
| Dim14 | 1 | | 173927 | NA | NA | NA |

Table S1: 58 per-question traits and 14 FAMD-Dimension derived traits taken forward for REGENIE GWAS.

#### Patterns of missingness amongst traits

It is advised to run REGENIE separately for binary and quantitative traits, and to further group traits according to missingness. I.e., for a group of three quantitative traits all with missingness < 15% and of similar value and without patterns (across sample) of missingness, REGENIE may be run for all three at once. We examined missing rates and patterns of missingness across the Experience of Pain questionnaires. We found missingness to vary widely, and that a majority of questions showed missingness discrepancies across samples, indicating it is not appropriate to run REGENIE on all/groups of traits at once, so REGENIE was performed separately per-question.

| Question | Missingness (%) | Type |
|---|---|---|
| Ever_had_osteoarthritis_affecting_one_or_more_joints_.e.g._hip._knee._shoulder._yn | 3.36 | Binary |
| Ever_had_rheumatoid_arthritis_affecting_one_or_more_joints_yn | 4.50 | Binary |
| Ever_had_cancer_pain_yn | 0.86 | Binary |
| Ever_had_carpal_tunnel_syndrome_yn | 2.40 | Binary |
| Ever_had_complex_regional_pain_syndrome_.also_known_as_CRPS._yn | 5.60 | Binary |
| Ever_had_chronic_post.surgical_pain_yn | 1.04 | Binary |
| Ever_had_diabetes_.Type_I_or_Type_II._yn | 0.43 | Binary |
| Ever_had_any_cause_of_nerve_damage.neuropathy_other_than_diabetic_neuropathy_yn | 2.56 | Binary |
| Ever_had_fibromyalgia_syndrome_yn | 2.69 | Binary |
| Ever_had_chronic_Fatigue_Syndrome_or_Myalgic_Encephalomyelitis_.M.E.._yn | 1.31 | Binary |
| Ever_had_gout_yn | 0.48 | Binary |
| Currently_experiencing_a_gout_flare_yn | 93.15 | Binary |
| Gout_causing_a_swollen_joint_now_yn | 93.17 | Binary |
| Gout_causing_a_warm_joint_now_yn | 93.19 | Binary |
| Ever_had_migraine_yn | 0.64 | Binary |
| Ever_had_pelvic_pain_yn | 1.11 | Binary |
| Ever_had_post_herpetic_neuralgia_.pain_after_shingles._yn | 0.55 | Binary |
| Troubled_by_pain_or_discomfort_present_for_more_than_3_months_yn | 0.26 | Binary |
| Pain_or_discomfort_all_over_the_body_in_the_last_3_months_yn | 43.45 | Binary |
| Pain_or_discomfort_in_both_feet_in_last_three_months_yn | 82.02 | Binary |
| Pain_or_discomfort_in_another_part_of_the_body_in_the_last_3_months_yn | 49.60 | Binary |
| Pain_or_tenderness_during_the_past_week_yn | 0.14 | Binary |
| Pain_or_cramps_in_lower_abdomen_in_past_six_months_yn | 0.08 | Binary |
| Depression_in_past_six_months_yn | 0.97 | Binary |
| Headache_in_past_six_months_yn | 0.07 | Binary |
| Burning_pain_present_in_pain_that_bothers_the_most_yn | 51.05 | Binary |
| Painful_cold_present_in_pain_that_bothers_the_most_yn | 51.56 | Binary |
| Electric_shocks_present_in_pain_that_bothers_the_most_yn | 51.02 | Binary |
| Tingling_present_in_pain_that_bothers_the_most_yn | 50.15 | Binary |
| Pins_and_needles_present_in_pain_that_bothers_the_most_yn | 50.04 | Binary |
| Numbness_present_in_pain_that_bothers_the_most_yn | 50.23 | Binary |
| Itching_present_in_pain_that_bothers_the_most_yn | 49.87 | Binary |
| Bad_and.or_recurring_headaches_at_any_time_in_life_yn | 0.13 | Binary |
| Visual_changes_before_or_near_the_onset_of_headaches_yn | 66.82 | Binary |
| Visual_changes_develop_slowly_before_or_near_the_onset_of_headaches_yn | 87.31 | Binary |
| Tingling_or_numbness_in_face._arms_or_legs_before_or_near_the_onset_of_headaches_yn | 66.81 | Binary |
| Tingling_and.or_numbness_spreads_slowly_before_or_near_the_onset_of_headaches_yn | 96.50 | Binary |

| | | |
|---|---|---|
| Develop_tiredness._yawning._concentration_problems._changes_in_mood_or_appetite._irritability._neck_stiffness._light_or_sound_sensitivity_before_or_near_the_onset_of_headaches_yn | 66.98 | Binary |
| Legs_and.or_feet_are_usually_numb_yn | 82.42 | Binary |
| Usually_have_burning_pain_in_legs_and.or_feet_yn | 82.42 | Binary |
| Feet_usually_too_sensitive_to_touch_yn | 82.40 | Binary |
| Usually_get_muscle_cramps_in_legs_and.or_feet_yn | 82.35 | Binary |
| Usually_have_prickling_feelings_in_legs_or_feet_yn | 82.53 | Binary |
| Legs_and_feet_usually_hurt_when_the_bed_covers_touch_skin_yn | 82.35 | Binary |
| Usually_able_to_tell_the_hot_water_from_the_cold_water_yn | 82.38 | Binary |
| Ever_had_an_open_sore_on_foot_yn | 82.37 | Binary |
| Ever_had_diabetic_neuropathy_yn | 82.65 | Binary |
| Feel_weak_all_over_most_of_the_time_yn | 82.53 | Binary |
| Feeling_in_feet_and_legs._symptoms_are_worse_at_night_yn | 82.71 | Binary |
| Legs_usually_hurt_when_walking_yn | 82.46 | Binary |
| Usually_able_to_sense_feet_when_walking_yn | 82.47 | Binary |
| Skin_on_feet_usually_so_dry_that_it_cracks_open_yn | 82.35 | Binary |
| Ever_had_an_amputation_yn | 82.27 | Binary |
| Persistent_or_recurrent_tiredness._weariness_or_fatigue_that_has_lasted_for_at_least_6_months_yn | 2.24 | Binary |
| Tiredness._weariness_or_fatigue_goes_away_when_resting_yn | 79.38 | Binary |
| Tiredness._weariness_or_fatigue_happening_only_because_of_exercising_and.or_working_too_much_yn | 80.21 | Binary |
| Tired_after_minimal_physical_or_mental_exertion_yn | 79.32 | Binary |
| Suffered_from_fatigue_or_exhaustion_in_the_last_week_yn | 1.23 | Binary |
| no_pain_relief_taken | 49.83 | Binary |
| X3mo_area_most_bothered_Headache | 57.94 | Binary |
| X3mo_area_most_bothered_Facial_Pain | 57.94 | Binary |
| X3mo_area_most_bothered_Neck_or_shoulder_pain | 57.94 | Binary |
| X3mo_area_most_bothered_Back_pain | 57.94 | Binary |
| X3mo_area_most_bothered_Stomach_or_abdominal_pain | 57.94 | Binary |
| X3mo_area_most_bothered_Hip_pain | 57.94 | Binary |
| X3mo_area_most_bothered_Knee_pain | 57.94 | Binary |
| X3mo_area_most_bothered_Pain_in_arms | 57.94 | Binary |
| X3mo_area_most_bothered_Pain_in_hands | 57.94 | Binary |
| X3mo_area_most_bothered_Pain_in_the_feet | 57.94 | Binary |
| X3mo_area_most_bothered_Chest_pain | 57.94 | Binary |
| X3mo_area_most_bothered_Legs | 57.94 | Binary |
| X3mo_area_most_bothered_None_of_the_above | 57.94 | Binary |
| All_over_body_pain_in_last_three_months_and_rating_of_pain_RATING_UNSPECIFIED | 43.33 | Binary |
| Head_pain_in_last_three_months_and_rating_of_pain_RATING_UNSPECIFIED | 49.50 | Binary |
| Face_pain_in_last_three_months_and_rating_of_pain_RATING_UNSPECIFIED | 49.50 | Binary |
| Neck_or_shoulder_pain_in_last_three_months_and_rating_of_pain_RATING_UNSPECIFIED | 49.50 | Binary |

| | | |
|---|---|---|
| Back_pain_in_last_three_months_and_rating_of_pain_RATING_UNSPECIFIED | 49.50 | Binary |
| Stomach_or_abdomen_pain_in_last_three_months_and_rating_of_pain_RATING_UNSPECIFIED | 49.50 | Binary |
| Hip_pain_in_last_three_months_and_rating_of_pain_RATING_UNSPECIFIED | 49.50 | Binary |
| Knee_pain_in_last_three_months_and_rating_of_pain_RATING_UNSPECIFIED | 49.51 | Binary |
| Arm_pain_in_last_three_months_and_rating_of_pain_RATING_UNSPECIFIED | 49.50 | Binary |
| Hand_pain_in_last_three_months_and_rating_of_pain_RATING_UNSPECIFIED | 49.50 | Binary |
| Feet_pain_in_last_three_months_and_rating_of_pain_RATING_UNSPECIFIED | 49.50 | Binary |
| Leg_pain_in_last_three_months_and_rating_of_pain_RATING_UNSPECIFIED | 49.50 | Binary |
| Chest_pain_in_last_three_months_and_rating_of_pain_RATING_UNSPECIFIED | 49.50 | Binary |
| pain_last_week_Undisclosed_area | 100.00 | Binary |
| pain_last_week_None_of_the_given_areas | 100.00 | Binary |
| pain_last_week_Left_shoulder | 100.00 | Binary |
| pain_last_week_Right_shoulder | 65.55 | Binary |
| pain_last_week_Upper_left_arm | 0.00 | Binary |
| pain_last_week_Upper_right_arm | 0.00 | Binary |
| pain_last_week_Lower_left_arm | 0.00 | Binary |
| pain_last_week_Lower_right_arm | 0.00 | Binary |
| pain_last_week_Left_hip | 0.00 | Binary |
| pain_last_week_Right_hip | 0.00 | Binary |
| pain_last_week_Upper_left_leg | 0.00 | Binary |
| pain_last_week_Upper_right_leg | 0.00 | Binary |
| pain_last_week_Lower_left_leg | 0.00 | Binary |
| pain_last_week_Lower_right_leg | 0.00 | Binary |
| pain_last_week_Left_jaw_pain | 0.00 | Binary |
| pain_last_week_Right_jaw_pain | 0.00 | Binary |
| pain_last_week_Chest_pain | 0.00 | Binary |
| pain_last_week_Abdomen | 0.00 | Binary |
| pain_last_week_Neck_pain | 0.00 | Binary |
| pain_last_week_Upper_back | 0.00 | Binary |
| pain_last_week_Lower_back | 0.00 | Binary |
| Duration_of_pain_questionnaire | 0 | quantitative |
| Average_pain_from_gout_in_the_past_24_hours_while_resting | 93.17 | quantitative |
| Length_of_time_of_pain_or_discomfort_likert | 43.65 | quantitative |
| Location_of_pain_during_the_past_week | 37.78 | quantitative |
| Fatigue_severity_over_the_past_week_likert | 0.07 | quantitative |
| Waking_unrefreshed_severity_over_the_past_week_likert | 0.07 | quantitative |
| Cognitive_symptoms_severity_over_the_past_week_likert | 0.07 | quantitative |

| | | |
|---|---|---|
| Number_of_days_with_headache_in_past_three_months | 67.02 | quantitative |
| When_worst_headaches_began | 68.58 | quantitative |
| When_worst_headaches_ended | 88.93 | quantitative |
| Days_per_month_having_headaches_when_they_were_at_their_worst | 68.31 | quantitative |
| Pain_worst_on_just_one_side_when_headaches_were_at_their_worst_likert | 67.14 | quantitative |
| Pain_pounding._pulsating_or_throbbing_when_headaches_were_at_their_worst_likert | 67.00 | quantitative |
| Pain_moderate_or_severe_when_headaches_were_at_their_worst_likert | 66.88 | quantitative |
| Pain_made_worse_by_routine_activities_when_headaches_were_at_their_worst_likert | 67.26 | quantitative |
| Felt_sick_or_being_sick_when_headaches_were_at_their_worst_likert | 66.66 | quantitative |
| Bothered_by_light_when_headaches_were_at_their_worst_likert | 66.71 | quantitative |
| Bothered_by_sound_when_headaches_were_at_their_worst_likert | 66.76 | quantitative |
| Number_of_days_in_the_last_3_months_headaches_interfered_with_ability_to_work._study_or_enjoy_life | 78.81 | quantitative |
| Scale_of_pain_that_bothers_most_at_its_worst_in_the_last_24_hours | 49.71 | quantitative |
| Scale_of_pain_that_bothers_most_at_its_least_in_the_last_24_hours | 49.84 | quantitative |
| Scale_of_pain_that_bothers_most_on_average | 49.80 | quantitative |
| Scale_of_pain_that_bothers_most_right_now | 49.72 | quantitative |
| Scale_of_how_much_relief_pain_treatments_or_medications_have_provided_in_the_last_24_hours | 79.67 | quantitative |
| Scale_of_how_much_pain_that_bothers_most_has_interfered_with_general_activity | 49.71 | quantitative |
| Scale_of_how_much_pain_that_bothers_most_has_interfered_with_mood | 49.74 | quantitative |
| Scale_of_how_much_pain_that_bothers_most_has_interfered_with_walking_ability | 49.72 | quantitative |
| Scale_of_how_much_pain_that_bothers_most_has_interfered_with_normal_work | 49.79 | quantitative |
| Scale_of_how_much_pain_that_bothers_most_has_interfered_with_relations_with_other_people | 49.77 | quantitative |
| Scale_of_how_much_pain_that_bothers_most_has_interfered_with_sleep | 49.69 | quantitative |
| Scale_of_how_much_pain_that_bothers_most_has_interfered_with_enjoyment_of_life | 49.71 | quantitative |
| Mobility_problems_today_likert | 0 | quantitative |
| Self.care_problems_today_likert | 0 | quantitative |
| Problems_doing_usual_activities_likert | 0 | quantitative |
| Pain.discomfort_today_likert | 0 | quantitative |
| Anxiety.depression_today_likert | 0 | quantitative |
| Scale_to_indicate_how_health_is_today | 0.37 | quantitative |
| Little_interest_or_pleasure_in_doing_things_over_the_last_two_weeks_likert | 0.29 | quantitative |
| Feeling_down._depressed._or_hopeless_over_the_last_two_weeks_likert | 0.44 | quantitative |

| | | |
|---|---|---|
| Trouble_falling_or_staying_asleep._or_sleeping_too_much_over_the_last_two_weeks_likert | 0.19 | quantitative |
| Feeling_tired_or_having_little_energy_over_the_last_two_weeks_likert | 0.25 | quantitative |
| Poor_appetite_or_overeating_over_the_last_two_weeks_likert | 0.16 | quantitative |
| Feeling_bad_about_self_over_the_last_two_weeks_likert | 0.45 | quantitative |
| Trouble_concentrating_over_the_last_two_weeks_likert | 0.18 | quantitative |
| Moving_or_speaking_slower_or_faster_than_usual_over_the_last_two_weeks_likert | 0.22 | quantitative |
| Thoughts_of_being_better_off_dead_or_of_hurting_self_over_the_last_two_weeks_likert | 0.71 | quantitative |
| Level_of_difficultly_depression_has_made_to_do_work._take_care_of_things_at_home._or_get_along_with_other_people_likert | 30.61 | quantitative |
| Motivation_is_lower_when_fatigued | 42.65 | quantitative |
| Exercise_brings_on_fatigue | 42.85 | quantitative |
| Easily_fatigued | 42.56 | quantitative |
| Fatigue_interferes_with_physical_functioning | 42.60 | quantitative |
| Fatigue_causes_frequent_problems | 42.61 | quantitative |
| Fatigue_prevents_sustained_physical_functioning | 42.65 | quantitative |
| Fatigue_interferes_with_carrying_out_certain_duties_and_responsibilities | 42.61 | quantitative |
| Fatigue_is_among_three_most_disabling_symptoms | 42.76 | quantitative |
| Fatigue_interferes_with_work._family_or_social_life | 42.62 | quantitative |
| All_over_body_pain_in_last_three_months_and_rating_of_pain | 43.50 | quantitative |
| Head_pain_in_last_three_months_and_rating_of_pain | 49.62 | quantitative |
| Face_pain_in_last_three_months_and_rating_of_pain | 49.64 | quantitative |
| Neck_or_shoulder_pain_in_last_three_months_and_rating_of_pain | 49.67 | quantitative |
| Back_pain_in_last_three_months_and_rating_of_pain | 49.67 | quantitative |
| Stomach_or_abdomen_pain_in_last_three_months_and_rating_of_pain | 49.69 | quantitative |
| Hip_pain_in_last_three_months_and_rating_of_pain | 49.78 | quantitative |
| Knee_pain_in_last_three_months_and_rating_of_pain | 49.65 | quantitative |
| Arm_pain_in_last_three_months_and_rating_of_pain | 49.68 | quantitative |
| Hand_pain_in_last_three_months_and_rating_of_pain | 49.65 | quantitative |
| Feet_pain_in_last_three_months_and_rating_of_pain | 49.66 | quantitative |
| Leg_pain_in_last_three_months_and_rating_of_pain | 49.75 | quantitative |
| Chest_pain_in_last_three_months_and_rating_of_pain | 49.74 | quantitative |
| days_since_complete | 0 | quantitative |
| duration_chronic_postsurg | 96.01 | quantitative |

| | | |
|---|---|---|
| worst_headaches_duration_months | 88.98 | quantitative |

Table S2: Experience of Pain questions and missingness (percent samples with NA)

#### Custom linkage disequilibrium scores for multiancestry GWAS sample

We generated custom LD-scores to use for heritability estimation and genetic correlation analysis with cov-ldsc. First, we removed any related individuals from the GWAS sample (using UKB Field 22021). Note that related individuals were included in original REGENIE GWAS analyses because REGENIE can handle population structure (to a certain degree) and cryptic relatedness appropriately[1,2]. We then down-sampled by taking a random sample of these unrelated individuals using R ‘sample’ function. We applied SNP QC (HWE $p < 1e-15$, mach-r2-filter 0.8 0.2, MAF $> 0.05$, exclusion of high-LD regions). We calculated the first 15 ancestry PCs (15 to match the number of PCs included as REGENIE GWAS covariates), and included them as covariates in ldscore calculation with ldsc.py using ‘--cov’ flag.

#### Heritability of each per-question Experience of Pain GWAS trait

We used command-line ldsc and GenomicSEM to obtain SNP-heritability estimates for 58 per-question GWAS traits. Confidence interval upper limits (‘UL’) and lower limits (‘LL’) for SNP-h2 estimates were obtained by multiplying SNP-h2-SE by 3.33 (critical Z value when alpha is 0.05/58 tests).

| trait | SNP-h2 | SE | UL | LL |
|---|---|---|---|---|
| qt_Duration_of_pain_questionnaire.sumstats.gz | 0.0864 | 0.0047 | 0.102051 | 0.070749 |
| qt_Pain.discomfort_today_likert.sumstats.gz | 0.0784 | 0.0045 | 0.093385 | 0.063415 |
| bt_Bad_and.or_recurring_headaches_at_any_time_in_life_yn.sumstats.gz | 0.0735 | 0.0049 | 0.089817 | 0.057183 |
| qt_Feeling_tired_or_having_little_energy_over_the_last_two_weeks_likert.sumstats.gz | 0.0723 | 0.0043 | 0.086619 | 0.057981 |
| qt_Scale_to_indicate_how_health_is_today.sumstats.gz | 0.0698 | 0.0041 | 0.083453 | 0.056147 |
| qt_Waking_unrefreshed_severity_over_the_past_week_likert.sumstats.gz | 0.0683 | 0.0042 | 0.082286 | 0.054314 |
| qt_Fatigue_severity_over_the_past_week_likert.sumstats.gz | 0.0623 | 0.0039 | 0.075287 | 0.049313 |
| bt_Troubled_by_pain_or_discomfort_present_for_more_than_3_months_yn.sumstats.gz | 0.0594 | 0.0042 | 0.073386 | 0.045414 |
| bt_Ever_had_migraine_yn.sumstats.gz | 0.0588 | 0.0044 | 0.073452 | 0.044148 |
| bt_Ever_had_osteoarthritis_affecting_one_or_more_joints_.e.g._hip._knee._shoulder._yn.sumstats.gz | 0.0575 | 0.0041 | 0.071153 | 0.043847 |
| qt_Trouble_falling_or_staying_asleep._or_sleeping_too_much_over_the_last_two_weeks_likert.sumstats.gz | 0.0568 | 0.004 | 0.07012 | 0.04348 |
| bt_Persistent_or_recurrent_tiredness._weariness_or_fatigue_that_has_lasted_for_at_least_6_months_yn.sum | 0.0563 | 0.004 | 0.06962 | 0.04298 |
| qt_Problems_doing_usual_activities_likert.sumstats.gz | 0.0563 | 0.0039 | 0.069287 | 0.043313 |
| qt_Little_interest_or_pleasure_in_doing_things_over_the_last_two_weeks_likert.sumstats.gz | 0.0541 | 0.0038 | 0.066754 | 0.041446 |
| qt_Cognitive_symptoms_severity_over_the_past_week_likert.sumstats.gz | 0.0536 | 0.004 | 0.06692 | 0.04028 |
| qt_Mobility_problems_today_likert.sumstats.gz | 0.0533 | 0.0038 | 0.065954 | 0.040646 |
| bt_Ever_had_diabetes_.Type_I_or_Type_II._yn.sumstats.gz | 0.0531 | 0.0051 | 0.070083 | 0.036117 |
| qt_Poor_appetite_or_overeating_over_the_last_two_weeks_likert.sumstats.gz | 0.0509 | 0.0038 | 0.063554 | 0.038246 |

| | | | | |
|---|---|---|---|---|
| bt_Pain_or_tenderness_during_the_past_week_yn.sumstats.gz | 0.0483 | 0.0037 | 0.060621 | 0.035979 |
| bt_Headache_in_past_six_months_yn.sumstats.gz | 0.0478 | 0.0039 | 0.060787 | 0.034813 |
| bt_Suffered_from_fatigue_or_exhaustion_in_the_last_week_yn.sumstats.gz | 0.0474 | 0.0038 | 0.060054 | 0.034746 |
| bt_pain_last_week_Lower_back.sumstats.gz | 0.0462 | 0.0036 | 0.058188 | 0.034212 |
| qt_Anxiety.depression_today_likert.sumstats.gz | 0.0437 | 0.0037 | 0.056021 | 0.031379 |
| bt_Ever_had_carpal_tunnel_syndrome_yn.sumstats.gz | 0.0434 | 0.0037 | 0.055721 | 0.031079 |
| qt_Feeling_down._depressed._or_hopeless_over_the_last_two_weeks_likert.sumstats.gz | 0.0434 | 0.0036 | 0.055388 | 0.031412 |
| qt_Trouble_concentrating_over_the_last_two_weeks_likert.sumstats.gz | 0.0415 | 0.0035 | 0.053155 | 0.029845 |
| qt_Feeling_bad_about_self_over_the_last_two_weeks_likert.sumstats.gz | 0.0413 | 0.0035 | 0.052955 | 0.029645 |
| bt_pain_last_week_Neck_pain.sumstats.gz | 0.0392 | 0.0036 | 0.051188 | 0.027212 |
| bt_Depression_in_past_six_months_yn.sumstats.gz | 0.0379 | 0.0034 | 0.049222 | 0.026578 |
| bt_Ever_had_gout_yn.sumstats.gz | 0.0376 | 0.0056 | 0.056248 | 0.018952 |
| bt_Pain_or_cramps_in_lower_abdomen_in_past_six_months_yn.sumstats.gz | 0.0298 | 0.0032 | 0.040456 | 0.019144 |
| qt_Self.care_problems_today_likert.sumstats.gz | 0.0274 | 0.0031 | 0.037723 | 0.017077 |
| qt_Moving_or_speaking_slower_or_faster_than_usual_over_the_last_two_weeks_likert.sumstats.gz | 0.026 | 0.003 | 0.03599 | 0.01601 |
| bt_pain_last_week_Right_hip.sumstats.gz | 0.0205 | 0.003 | 0.03049 | 0.01051 |
| bt_Ever_had_rheumatoid_arthritis_affecting_one_or_more_joints_yn.sumstats.gz | 0.02 | 0.0031 | 0.030323 | 0.009677 |
| bt_Ever_had_any_cause_of_nerve_damage.neuropathy_other_than_diabetic_neuropathy_yn.sumstats.gz | 0.0188 | 0.003 | 0.02879 | 0.00881 |
| bt_pain_last_week_Upper_back.sumstats.gz | 0.0182 | 0.0028 | 0.027524 | 0.008876 |
| bt_pain_last_week_Left_hip.sumstats.gz | 0.017 | 0.0028 | 0.026324 | 0.007676 |
| bt_pain_last_week_Upper_right_leg.sumstats.gz | 0.017 | 0.003 | 0.02699 | 0.00701 |
| bt_Ever_had_pelvic_pain_yn.sumstats.gz | 0.0167 | 0.0031 | 0.027023 | 0.006377 |
| bt_pain_last_week_Abdomen.sumstats.gz | 0.0156 | 0.0028 | 0.024924 | 0.006276 |
| bt_pain_last_week_Upper_left_leg.sumstats.gz | 0.0146 | 0.0028 | 0.023924 | 0.005276 |
| bt_pain_last_week_Lower_left_leg.sumstats.gz | 0.0144 | 0.0028 | 0.023724 | 0.005076 |
| bt_pain_last_week_Lower_right_leg.sumstats.gz | 0.0143 | 0.0028 | 0.023624 | 0.004976 |
| bt_pain_last_week_Chest_pain.sumstats.gz | 0.0142 | 0.0029 | 0.023857 | 0.004543 |
| bt_pain_last_week_Upper_left_arm.sumstats.gz | 0.014 | 0.0028 | 0.023324 | 0.004676 |
| bt_Ever_had_chronic_post.surgical_pain_yn.sumstats.gz | 0.0133 | 0.0028 | 0.022624 | 0.003976 |
| qt_Thoughts_of_being_better_off_dead_or_of_hurting_self_over_the_last_two_weeks_likert.sumstats.gz | 0.013 | 0.0027 | 0.021991 | 0.004009 |
| bt_Ever_had_fibromyalgia_syndrome_yn.sumstats.gz | 0.0095 | 0.0027 | 0.018491 | 0.000509 |
| qt_days_since_complete.sumstats.gz | 0.0094 | 0.0027 | 0.018391 | 0.000409 |
| bt_Ever_had_chronic_Fatigue_Syndrome_or_Myalgic_Encephalomyelitis_.M.E.._yn.sumstats.gz | 0.0084 | 0.0026 | 0.017058 | -0.000258 |
| bt_Ever_had_post_herpetic_neuralgia_.pain_after_shingles._yn.sumstats.gz | 0.0084 | 0.0027 | 0.017391 | -0.000591 |
| bt_pain_last_week_Upper_right_arm.sumstats.gz | 0.0079 | 0.0027 | 0.016891 | -0.001091 |
| bt_pain_last_week_Lower_right_arm.sumstats.gz | 0.0071 | 0.0025 | 0.015425 | -0.001225 |
| bt_pain_last_week_Left_jaw_pain.sumstats.gz | 0.0062 | 0.0025 | 0.014525 | -0.002125 |
| bt_pain_last_week_Lower_left_arm.sumstats.gz | 0.0056 | 0.0025 | 0.013925 | -0.002725 |

| | | | | |
|---|---|---|---|---|
| bt_Ever_had_cancer_pain_yn.sumstats.gz | 0.0035 | 0.0026 | 0.012158 | -0.005158 |
| bt_pain_last_week_Right_jaw_pain.sumstats.gz | 0.0029 | 0.0024 | 0.010892 | -0.005092 |

Table S3. SNP-heritability for each-question trait.

| Trait | Link | Source | Total N | Case | Control |
|---|---|---|---|---|---|
| Chronic overlapping pain conditions (COPC) | COPC2025 | Johnston et al. 2024[3] | 578,561 | N/A | N/A |
| Multisite chronic pain (MCP) | MCP 2019 | Johnston et al. 2019[4] | 387,649 | N/A | N/A |
| Fibromyalgia | FIBRO2026 | Bright et al. 2025[5] | 1,727,572 | 85,139 | 1,642,433 |
| Migraine | mig2021-older | Jiang et al. 2021[6] | 456,348 | 1,488 | 454,860 |
| Rheumatoid arthritis (RA) | RA2020 - older | Ha et al. 2021[7] | 58,284 | 14,361 | 43,923 |
| Broad headache | headache | Meng et al. 2018[8] | 223,773 | 74,461 | 149,312 |
| Chronic widespread pain (CWP) | CWP2021 | Rahman et al. 2021[9] | 249,843 | 6,914 | 242,929 |
| Endometriosis (Endo.) | END2023 | FinnGenn (R9, May 2023)[10] | 122,652 | 15,088 | 107,564 |
| Inflammatory bowel syndrome (IBS) | IBS2021 | Eijsbouts et al. 2021[11] | 486,601 | 53,400 | 433,201 |
| Low back pain (LBP) | LBP | Suri et al. 2021[12] | 100,811 | 49,182 | 51,629 |
| P-factor | PFACTOR2025 | Grotzinger et. al. 20[13] | 2168621 | N/A | N/A |
| Attention deficit hyperactivity disorder (ADHD) | ADHD 2022 | Demontis et al. 2023[14] | 225,534 | 38,691 | 186,843 |
| Autism spectrum disorder (ASD) | ASD2019 | Grove et al. 2019[15] | 46,350 | 18,381 | 27,969 |
| Anorexia nervosa (AN) | AN2025 | Termorshuizen et al. 2025 (preprint)[16] | 72,517 | 16,992 | 55,525 |
| Anxiety (ANX) | ANX2026 | Strom et al. 2026[17] | 851,685 | 122,083 | 729,602 |
| Binge eating (BE) | BE2025 | Termorshuizen et al. 2025 (preprint)[16] | 1,266,715 | 39,279 | 1,227,436 |
| Bipolar disorder (BP) | BP2024 | O'Connell et al. 2025[18] | 840,309 | 59,287 | 781,022 |
| Major depressive disorder (MDD) | MDD2025 | Adams et al. 2025[19] | 5,053,033 | 688,808 | 4,364,225 |
| Obsessive-compulsive disorder (OCD) | OCD2025 | Strom et al. 2025[20] | 1138106 | 23493 | 1114613 |
| Post-traumatic stress disorder (PTSD) | PTSD2024 | Nievergelt et. al. 2024[21] | 1,222,882 | 137,136 | 1,085,746 |
| Schizophrenia (SCZ) | SCZ2022 | Trubetskoy et al. 2022[22] | 320,404 | 76,755 | 243,649 |
| Substance use disorder (SUD) | SUD2023 | Hatoum et. al. 2023[23] | 1,025,550 | N/A | N/A |
| Insomnia | Insomnia | Jansen et al 2019[24] | 386,533 | 109,402 | 277,131 |
| Pain intensity | PainIntensity | Toikumo et al 2024[25] | 598,399 | N/A | N/A |

Table S4. List of GWAS traits used for genetic correlation analyses.

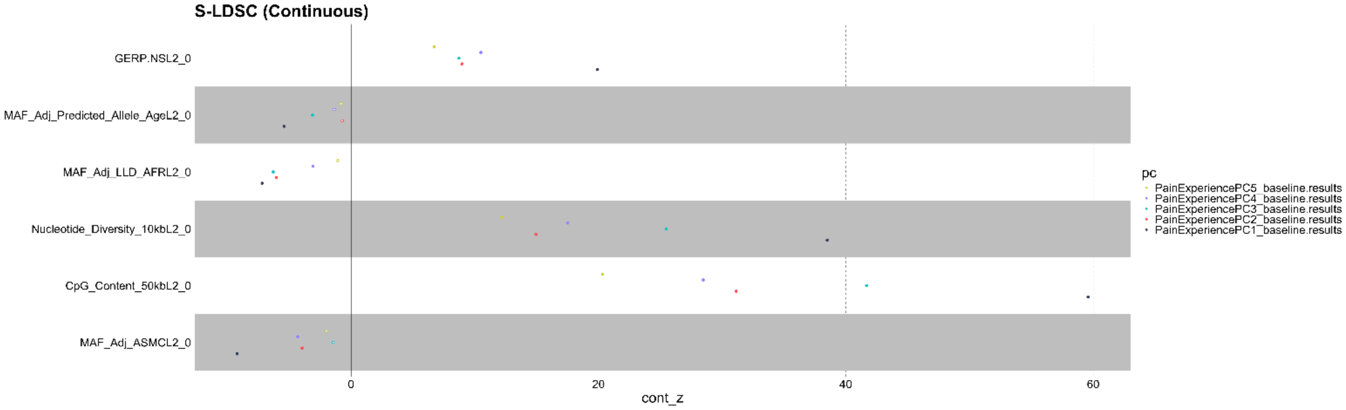


**Figure S2: S-LDSC results for Dimensions 1-5, continuous annotations. Solid points = significant enrichment.**

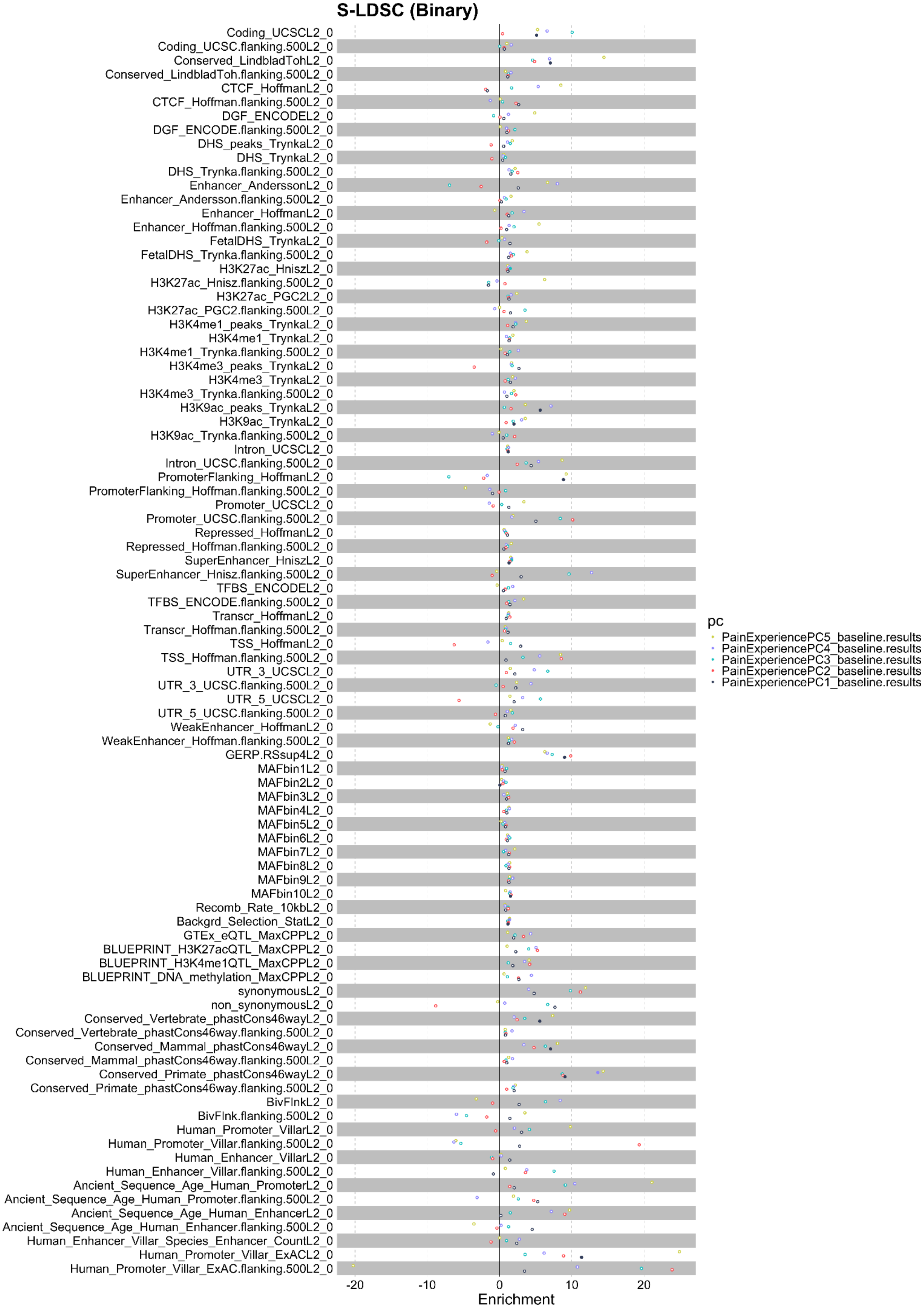

S-LDSC (Binary)
Coding_UCSCL2_0
Coding_UCSC.flanking.500L2_0
Conserved_LindbladTohL2_0
Conserved_LindbladToh.flanking.500L2_0
CTCF_HoffmanL2_0
CTCF_Hoffman.flanking.500L2_0
DGF_ENCODEL2_0
DGF_ENCODE.flanking.500L2_0
DHS_peaks_TrynkaL2_0
DHS_TrynkaL2_0
DHS_Trynka.flanking.500L2_0
Enhancer_AnderssonL2_0
Enhancer_Andersson.flanking.500L2_0
Enhancer_HoffmanL2_0
Enhancer_Hoffman.flanking.500L2_0
FetalDHS_TrynkaL2_0
FetalDHS_Trynka.flanking.500L2_0
H3K27ac_HniszL2_0
H3K27ac_Hnisz.flanking.500L2_0
H3K27ac_PGC2L2_0
H3K27ac_PGC2.flanking.500L2_0
H3K4me1_peaks_TrynkaL2_0
H3K4me1_TrynkaL2_0
H3K4me1_Trynka.flanking.500L2_0
H3K4me3_peaks_TrynkaL2_0
H3K4me3_TrynkaL2_0
H3K4me3_Trynka.flanking.500L2_0
H3K9ac_peaks_TrynkaL2_0
H3K9ac_TrynkaL2_0
H3K9ac_Trynka.flanking.500L2_0
Intron_UCSCL2_0
Intron_UCSC.flanking.500L2_0
PromoterFlanking_HoffmanL2_0
PromoterFlanking_Hoffman.flanking.500L2_0
Promoter_UCSCL2_0
Promoter_UCSC.flanking.500L2_0
Repressed_HoffmanL2_0
Repressed_Hoffman.flanking.500L2_0
SuperEnhancer_HniszL2_0
SuperEnhancer_Hnisz.flanking.500L2_0
TFBS_ENCODEL2_0
TFBS_ENCODE.flanking.500L2_0
Transcr_HoffmanL2_0
Transcr_Hoffman.flanking.500L2_0
TSS_HoffmanL2_0
TSS_Hoffman.flanking.500L2_0
UTR_3_UCSCL2_0
UTR_3_UCSC.flanking.500L2_0
UTR_5_UCSCL2_0
UTR_5_UCSC.flanking.500L2_0
WeakEnhancer_HoffmanL2_0
WeakEnhancer_Hoffman.flanking.500L2_0
GERP.RSsup4L2_0
MAFbin1L2_0
MAFbin2L2_0
MAFbin3L2_0
MAFbin4L2_0
MAFbin5L2_0
MAFbin6L2_0
MAFbin7L2_0
MAFbin8L2_0
MAFbin9L2_0
MAFbin10L2_0
Recomb_Rate_10kbL2_0
Backgrd_Selection_StatL2_0
GTEx_eQTL_MaxCPPL2_0
BLUEPRINT_H3K27acQTL_MaxCPPL2_0
BLUEPRINT_H3K4me1QTL_MaxCPPL2_0
BLUEPRINT_DNA_methylation_MaxCPPL2_0
synonymousL2_0
non_synonymousL2_0
Conserved_Vertebrate_phastCons46wayL2_0
Conserved_Vertebrate_phastCons46way.flanking.500L2_0
Conserved_Mammal_phastCons46wayL2_0
Conserved_Mammal_phastCons46way.flanking.500L2_0
Conserved_Primate_phastCons46wayL2_0
Conserved_Primate_phastCons46way.flanking.500L2_0
BivFlnkL2_0
BivFlnk.flanking.500L2_0
Human_Promoter_VillarL2_0
Human_Promoter_Villar.flanking.500L2_0
Human_Enhancer_VillarL2_0
Human_Enhancer_Villar.flanking.500L2_0
Ancient_Sequence_Age_Human_PromoterL2_0
Ancient_Sequence_Age_Human_Promoter.flanking.500L2_0
Ancient_Sequence_Age_Human_EnhancerL2_0
Ancient_Sequence_Age_Human_Enhancer.flanking.500L2_0
Human_Enhancer_Villar_Species_Enhancer_CountL2_0
Human_Promoter_Villar_ExACL2_0
Human_Promoter_Villar_ExAC.flanking.500L2_0
-20
-10
0
10
20
Enrichment
pc
PainExperiencePC5_baseline.results
PainExperiencePC4_baseline.results
PainExperiencePC3_baseline.results
PainExperiencePC2_baseline.results
PainExperiencePC1_baseline.results

**Figure S3: S-LDSC results for Dimensions 1-5, categorical annotations. Solid points = significant enrichment.**

#### Comparison of S-PrediXcan using European genetic ancestry Dimension 1 GWAS with that using multi-ancestry Dimension 1 GWAS

Available MASHR GTEx models were built using European ancestry GTEx donors. In order to check that trait-associated GREX was similar when applying models to a European ancestry and to a multiancestry set of summary statistics, we applied S-PrediXcan to Dimension 1 GWAS (multiancestry) and Dimension 1 GWAS (European/white British only) summary statistics separately. GWAS of Dimension 1 in white British sample was carried out as described for multiancestry, except isolating a sample with UKB Field 22006 = 1 (white British ancestry). We then carried out two Welch 2-sample T tests, the first comparing Z scores for all tested genes from the two analyses for whole blood ($p = 0.73$), and the second comparing Z scores for all tested genes that were significant in either analysis for whole blood ($p = 0.92$). Results suggest applying these GTEx predictor models to our particular multiancestry GWAS is acceptable.

#### Comparison of power to find trait-associated SNPs across GWAS

We used R package ‘genpwr’[1] to compare power across the 58 each-question GWAS, Dimension 1 GWAS, and a previously published publicly available set of GWAS summary statistics for multisite chronic pain, another chronic pain phenotype and UKB GWAS study.

For binary traits we used the genpwr function ‘power.calc’ for each SNP associated at $p < 5 \times 10^{-8}$ (genome wide significant, GWS). We set test and true model flags to be ‘additive’ and obtained an odds ratio to supply to the function by taking the natural log of the association beta for each SNP. We then took the range of estimated power values (minimum power and maximum power) across all GWS SNPs. For quantitative traits we used function ‘power.calc.linear’ and set sd_y = 1 (as traits were previously INT normalized).

| trait | N_total | Case.Rate | nsigsnp | min_power | max_power | min_MAF | max_MAF | min_ES | max_ES |
| --- | --- | --- | --- | --- | --- | --- | --- | --- | --- |
| Dimension_1 | 173927 | NA | 806 | 0.45 | 0.96 | 0.042 | 0.499 | -0.03 | 0.05 |
| bt_pain_last_week_Upper_right_leg | 173927 | 0.07 | 2 | 0.63 | 0.72 | 0.024 | 0.025 | 0.24 | 0.25 |
| bt_Ever_had_osteoarthritis_affecting_one_or_more_joints_.e.g._hip._knee._shoulder._yn | 168078 | 0.31 | 243 | 0.59 | 1.00 | 0.020 | 0.498 | -0.06 | 0.19 |
| bt_Headache_in_past_six_months_yn | 173801 | 0.34 | 502 | 0.59 | 1.00 | 0.061 | 0.492 | -0.08 | 0.10 |
| bt_Bad_and.or_recurring_headaches_at_any_time_in_life_yn | 173697 | 0.34 | 1590 | 0.58 | 1.00 | 0.029 | 0.498 | -0.12 | 0.16 |
| bt_pain_last_week_Lower_back | 173927 | 0.19 | 2 | 0.58 | 0.58 | 0.368 | 0.368 | -0.05 | -0.05 |
| bt_Troubled_by_pain_or_discomfort_present_for_more_than_3_months_yn | 173476 | 0.57 | 13 | 0.57 | 0.68 | 0.017 | 0.493 | -0.16 | 0.04 |
| bt_Ever_had_gout_yn | 173087 | 0.07 | 3128 | 0.56 | 1.00 | 0.011 | 0.500 | -0.44 | 0.49 |
| bt_Suffered_from_fatigue_or_exhaustion_in_the_last_week_yn | 171800 | 0.34 | 25 | 0.55 | 0.72 | 0.111 | 0.496 | -0.07 | 0.06 |
| bt_Pain_or_tenderness_during_the_past_week_yn | 173696 | 0.62 | 48 | 0.54 | 0.83 | 0.327 | 0.476 | -0.04 | 0.05 |

| | | | | | | | | | |
|---|---|---|---|---|---|---|---|---|---|
| bt_Ever_had_migraine_yn | 172817 | 0.20 | 712 | 0.54 | 1.00 | 0.061 | 0.493 | -0.09 | 0.11 |
| bt_Ever_had_carpal_tunnel_syndrome_yn | 169752 | 0.09 | 280 | 0.54 | 0.98 | 0.020 | 0.499 | -0.27 | 0.16 |
| bt_pain_last_week_Upper_left_leg | 173927 | 0.05 | 7 | 0.53 | 0.54 | 0.028 | 0.028 | 0.24 | 0.24 |
| bt_Ever_had_post_herpetic_neuralgia_.pain_after_shingles._yn | 172982 | 0.04 | 2644 | 0.51 | 0.99 | 0.058 | 0.499 | -0.33 | 0.16 |
| bt_Ever_had_diabetes_.Type_I_or_Type_II._yn | 173172 | 0.07 | 5981 | 0.51 | 1.00 | 0.010 | 0.499 | -0.58 | 0.46 |
| bt_Persistent_or_recurrent_tiredness._weariness_or_fatigue_that_has_lasted_for_at_least_6_months_yn | 170052 | 0.22 | 18 | 0.50 | 0.65 | 0.117 | 0.292 | -0.07 | 0.07 |
| bt_Ever_had_rheumatoid_arthritis_affecting_one_or_more_joints_yn | 166105 | 0.07 | 1733 | 0.46 | 1.00 | 0.016 | 0.500 | -0.13 | 0.43 |
| qt_days_since_complete | 173927 | NA | 3 | 0.56 | 0.57 | 0.201 | 0.202 | 0.02 | 0.02 |
| qt_Scale_to_indicate_how_health_is_today | 173289 | NA | 94 | 0.44 | 0.55 | 0.194 | 0.370 | -0.02 | 0.02 |
| qt_Duration_of_pain_questionnaire | 173927 | NA | 1936 | 0.42 | 1.00 | 0.025 | 0.498 | -0.11 | 0.05 |
| qt_Pain.discomfort_today_likert | 173927 | NA | 112 | 0.16 | 0.40 | 0.040 | 0.492 | -0.02 | 0.04 |
| qt_Waking_unrefreshed_severity_over_the_past_week_likert | 173797 | NA | 287 | 0.16 | 0.49 | 0.052 | 0.478 | -0.03 | 0.03 |
| qt_Fatigue_severity_over_the_past_week_likert | 173811 | NA | 137 | 0.15 | 0.37 | 0.103 | 0.419 | -0.03 | 0.03 |
| qt_Trouble_falling_or_staying_asleep._or_sleeping_too_much_over_the_last_two_weeks_likert | 173584 | NA | 14 | 0.14 | 0.58 | 0.045 | 0.488 | -0.02 | 0.04 |
| qt_Feeling_tired_or_having_little_energy_over_the_last_two_weeks_likert | 173505 | NA | 364 | 0.13 | 0.54 | 0.100 | 0.499 | -0.03 | 0.03 |
| qt_Problems_doing_usual_activities_likert | 173927 | NA | 143 | 0.08 | 0.22 | 0.226 | 0.499 | -0.02 | 0.02 |
| qt_Cognitive_symptoms_severity_over_the_past_week_likert | 173804 | NA | 201 | 0.08 | 1.00 | 0.016 | 0.444 | -0.08 | 0.06 |
| qt_Mobility_problems_today_likert | 173927 | NA | 58 | 0.07 | 0.23 | 0.027 | 0.457 | -0.03 | 0.05 |
| qt_Little_interest_or_pleasure_in_doing_things_over_the_last_two_weeks_likert | 173422 | NA | 20 | 0.05 | 0.20 | 0.094 | 0.442 | -0.02 | 0.02 |
| qt_Feeling_down._depressed._or_hopeless_over_the_last_two_weeks_likert | 173168 | NA | 2 | 0.05 | 0.11 | 0.337 | 0.420 | -0.01 | 0.02 |
| qt_Poor_appetite_or_overeating_over_the_last_two_weeks_likert | 173651 | NA | 53 | 0.04 | 0.11 | 0.148 | 0.445 | -0.02 | 0.02 |
| qt_Trouble_concentrating_over_the_last_two_weeks_likert | 173624 | NA | 68 | 0.03 | 0.09 | 0.345 | 0.393 | -0.01 | -0.01 |
| qt_Self.care_problems_today_likert | 173927 | NA | 2 | 0.01 | 0.03 | 0.010 | 0.036 | -0.03 | 0.06 |
| Multisite Chronic Pain[2] | 387649 | NA | 1748 | 0.47 | 0.98 | 0.013 | 0.49 | -0.062 | 0.034 |

Table S5: power calculations for each GWAS. Nsigsnp = number of GWS SNPs, ES = effect size (association beta), MAF = minor allele frequency. ‘min’ = minimum amongst GWS SNP subset, ‘max’ = maximum amongst GWS SNP subset.

We also compared power across effect sizes, for multisite chronic pain (MCP), Dimension 1 GWAS, GWAS for the binary trait with the most balanced case/control ratio (‘bt_Troubled_by_pain_or_discomfort_present_for_more_than_3_months_yn’, 0.56), and for one of the quantitative traits (‘qt_Pain.discomfort_today_likert’).

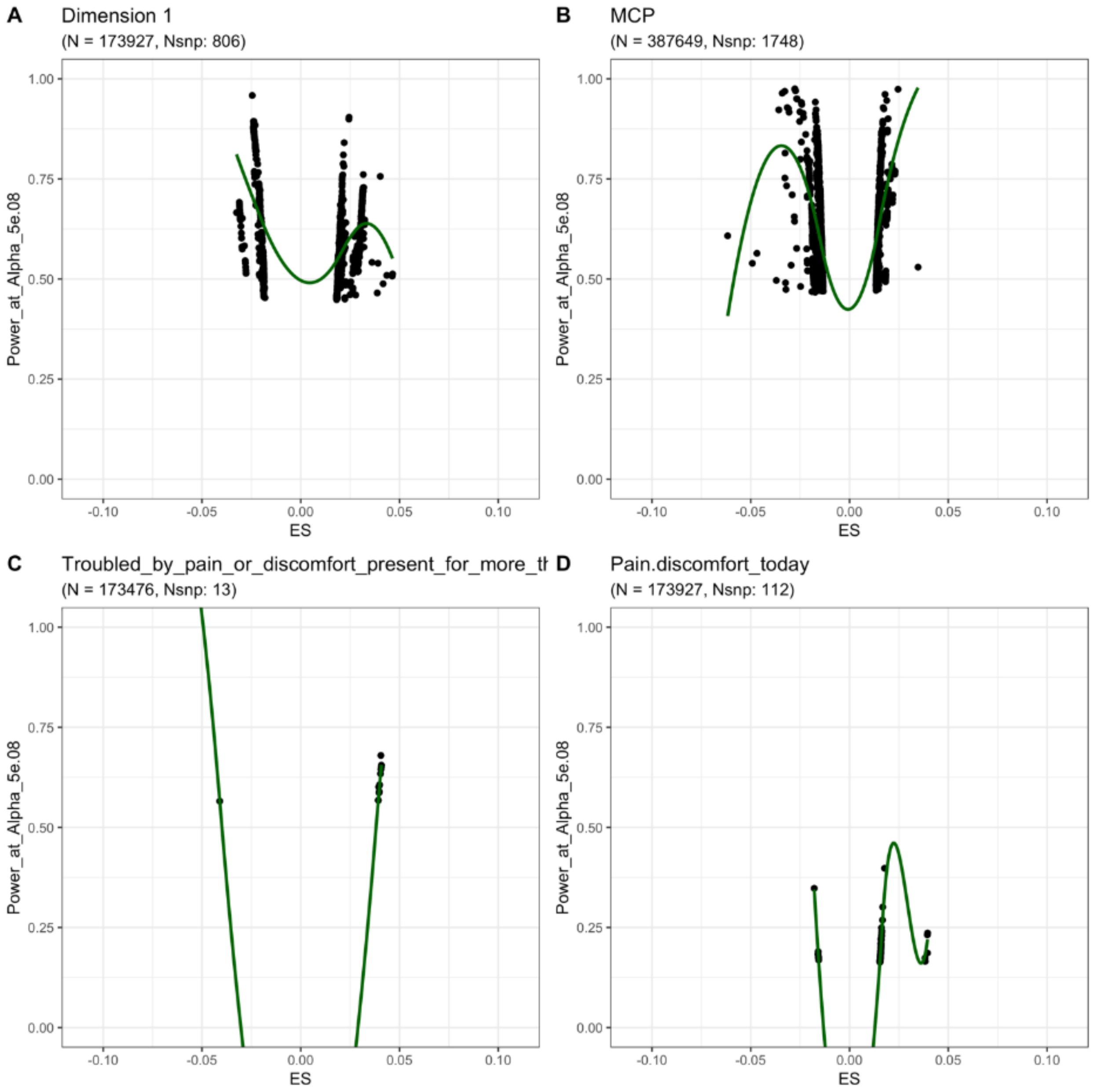


Figure S4: ES = Effect Size (beta), Nsnp = number of GWS SNPs, N = GWAS sample size, MCP = multisite chronic pain. A-D: Power vs effect size for GWAS SNPs at $p < 5 \times 10^{-8}$ for Dimension 1, MCP, ‘bt_Troubled_by_pain_or_discomfort_present_for_more_than_3_months_yn’, and ‘qt_Pain.discomfort_today_likert’ respectively. Green line = loess fit curve.

When comparing Dimension 1 GWAS (Fig S4 A) to traditional single-trait binary and quantitative trait GWAS (Fig S4 C & D), increase in maximum power, along with increase in number of significant findings is seen, despite virtually identical sample sizes. The distribution of power to find each GWS SNP in Dimension 1 begins to resemble that of Multisite Chronic Pain, a quantitative trait GWAS in a homogenous genetic ancestry population (white British genetic ancestry) where sample size is more than twice that of Dimension 1.

#### References


1. Mbatchou, J., Barnard, L., Backman, J., Marcketta, A., Kosmicki, J.A., Ziyatdinov, A., Benner, C., O’Dushlaine, C., Barber, M., Boutkov, B., et al. (2021). Computationally efficient whole-genome regression for quantitative and binary traits. Nat Genet *53*, 1097–1103. https://doi.org/10.1038/s41588-021-00870-7.

2. F.A.Q. - regenie https://rgcgithub.github.io/regenie/faq/.

3. Johnston, K.J.A., Signer, R., and Huckins, L.M. (2024). Chronic overlapping pain conditions and nociplastic pain. HGG Adv *6*, 100381. https://doi.org/10.1016/j.xhgg.2024.100381.

4. Johnston, K.J.A., Adams, M.J., Nicholl, B.I., Ward, J., Strawbridge, R.J., Ferguson, A., McIntosh, A.M., Bailey, M.E.S., and Smith, D.J. (2019). Genome-wide association study of multisite chronic pain in UK Biobank. PLOS Genetics *15*, e1008164. https://doi.org/10.1371/journal.pgen.1008164.

5. The genetics of fibromyalgia and its relationships to psychiatric and medical traits | Nature Communications https://www.nature.com/articles/s41467-026-75256-6.

6. Jiang, L., Zheng, Z., Fang, H., and Yang, J. (2021). A generalized linear mixed model association tool for biobank-scale data. Nat Genet *53*, 1616–1621. https://doi.org/10.1038/s41588-021-00954-4.

7. Ha, E., Bae, S.-C., and Kim, K. (2021). Large-scale meta-analysis across East Asian and European populations updated genetic architecture and variant-driven biology of rheumatoid arthritis, identifying 11 novel susceptibility loci. Ann Rheum Dis *80*, 558–565. https://doi.org/10.1136/annrheumdis-2020-219065.

8. Meng, W., Adams, M.J., Hebert, H.L., Deary, I.J., McIntosh, A.M., and Smith, B.H. (2018). A Genome-Wide Association Study Finds Genetic Associations with Broadly-Defined Headache in UK Biobank (N = 223,773). EBioMedicine *28*, 180–186. https://doi.org/10.1016/j.ebiom.2018.01.023.

9. Rahman, M.S., Winsvold, B.S., Chavez Chavez, S.O., Børte, S., Tsepilov, Y.A., Sharapov, S.Z., HUNT All-In Pain, Aulchenko, Y.S., Hagen, K., Fors, E.A., et al. (2021). Genome-wide association study identifies *RNF123* locus as associated with chronic widespread musculoskeletal pain. Ann Rheum Dis *80*, 1227–1235. https://doi.org/10.1136/annrheumdis-2020-219624.

10. Kurki, M.I., Karjalainen, J., Palta, P., Sipilä, T.P., Kristiansson, K., Donner, K.M., Reeve, M.P., Laivuori, H., Aavikko, M., Kaunisto, M.A., et al. (2023). FinnGen provides genetic insights

from a well-phenotyped isolated population. Nature *613*, 508–518. https://doi.org/10.1038/s41586-022-05473-8.

11. Eijsbouts, C., Zheng, T., Kennedy, N.A., Bonfiglio, F., Anderson, C.A., Moutsianas, L., Holliday, J., Shi, J., Shringarpure, S., 23andMe Research Team, et al. (2021). Genome-wide analysis of 53,400 people with irritable bowel syndrome highlights shared genetic pathways with mood and anxiety disorders. Nat Genet *53*, 1543–1552. https://doi.org/10.1038/s41588-021-00950-8.

12. Suri, P., Stanaway, I.B., Zhang, Y., Freidin, M.B., Tsepilov, Y.A., Carrell, D.S., Williams, F.M.K., Aulchenko, Y.S., Hakonarson, H., Namjou, B., et al. (2021). Genome-wide association studies of low back pain and lumbar spinal disorders using electronic health record data identify a locus associated with lumbar spinal stenosis. Pain *Publish Ahead of Print*. https://doi.org/10.1097/j.pain.0000000000002221.

13. Grotzinger, A.D., Werme, J., Peyrot, W.J., Frei, O., de Leeuw, C., Bicks, L.K., Guo, Q., Margolis, M.P., Coombes, B.J., Batzler, A., et al. (2026). Mapping the genetic landscape across 14 psychiatric disorders. Nature *649*, 406–415. https://doi.org/10.1038/s41586-025-09820-3.

14. Demontis, D., Walters, G.B., Athanasiadis, G., Walters, R., Therrien, K., Nielsen, T.T., Farajzadeh, L., Voloudakis, G., Bendl, J., Zeng, B., et al. (2023). Genome-wide analyses of attention deficit hyperactivity disorder identify 27 risk loci, refine the genetic architecture, and implicate several cognitive domains. Nat Genet *55*, 198–208. https://doi.org/10.1038/s41588-022-01285-8.

15. Grove, J., Ripke, S., Als, T.D., Mattheisen, M., Walters, R.K., Won, H., Pallesen, J., Agerbo, E., Andreassen, O.A., Anney, R., et al. (2019). Identification of common genetic risk variants for autism spectrum disorder. Nat Genet *51*, 431–444. https://doi.org/10.1038/s41588-019-0344-8.

16. Genome-wide association studies of binge-eating behaviour and anorexia nervosa yield insights into the unique and shared biology of eating disorder phenotypes | medRxiv https://www.medrxiv.org/content/10.1101/2025.01.31.25321397v1.full.

17. Strom, N.I., Verhulst, B., Bacanu, S.-A., Cheesman, R., Purves, K.L., Gedik, H., Mitchell, B.L., Kwong, A.S., Faucon, A.B., Singh, K., et al. (2026). Genome-wide association study of major anxiety disorders in 122,341 European-ancestry cases identifies 58 loci and highlights GABAergic signaling. Nat Genet *58*, 275–288. https://doi.org/10.1038/s41588-025-02485-8.

18. O’Connell, K.S., Koromina, M., van der Veen, T., Boltz, T., David, F.S., Yang, J.M.K., Lin, K.-H., Wang, X., Coleman, J.R.I., Mitchell, B.L., et al. (2025). Genomics yields biological and phenotypic insights into bipolar disorder. Nature *639*, 968–975. https://doi.org/10.1038/s41586-024-08468-9.

19. Major Depressive Disorder Working Group of the Psychiatric Genomics Consortium. Electronic address: andrew.mcintosh@ed.ac.uk and Major Depressive Disorder Working Group of the Psychiatric Genomics Consortium (2025). Trans-ancestry genome-wide study of depression identifies 697 associations implicating cell types and pharmacotherapies. Cell *188*, 640-652.e9. https://doi.org/10.1016/j.cell.2024.12.002.

20. Strom, N.I., Gerring, Z.F., Galimberti, M., Yu, D., Halvorsen, M.W., Abdellaoui, A., Rodriguez-Fontenla, C., Sealock, J.M., Bigdeli, T., Coleman, J.R., et al. (2025). Genome-wide analyses identify 30 loci associated with obsessive–compulsive disorder. Nat Genet *57*, 1389–1401. https://doi.org/10.1038/s41588-025-02189-z.

21. Nievergelt, C.M., Maihofer, A.X., Atkinson, E.G., Chen, C.-Y., Choi, K.W., Coleman, J.R.I., Daskalakis, N.P., Duncan, L.E., Polimanti, R., Aaronson, C., et al. (2024). Genome-wide association analyses identify 95 risk loci and provide insights into the neurobiology of post-traumatic stress disorder. Nat Genet *56*, 792–808. https://doi.org/10.1038/s41588-024-01707-9.

22. Trubetskoy, V., Pardiñas, A.F., Qi, T., Panagiotaropoulou, G., Awasthi, S., Bigdeli, T.B., Bryois, J., Chen, C.-Y., Dennison, C.A., Hall, L.S., et al. (2022). Mapping genomic loci implicates genes and synaptic biology in schizophrenia. Nature *604*, 502–508. https://doi.org/10.1038/s41586-022-04434-5.

23. Hatoum, A.S., Colbert, S.M.C., Johnson, E.C., Huggett, S.B., Deak, J.D., Pathak, G.A., Jennings, M.V., Paul, S.E., Karcher, N.R., Hansen, I., et al. (2023). Multivariate genome-wide association meta-analysis of over 1 million subjects identifies loci underlying multiple substance use disorders. Nat. Mental Health *1*, 210–223. https://doi.org/10.1038/s44220-023-00034-y.

24. Jansen, P.R., Watanabe, K., Stringer, S., Skene, N., Bryois, J., Hammerschlag, A.R., de Leeuw, C.A., Benjamins, J.S., Muñoz-Manchado, A.B., Nagel, M., et al. (2019). Genome-wide analysis of insomnia in 1,331,010 individuals identifies new risk loci and functional pathways. Nat Genet *51*, 394–403. https://doi.org/10.1038/s41588-018-0333-3.

25. Toikumo, S., Vickers-Smith, R., Jinwala, Z., Xu, H., Saini, D., Hartwell, E., Venegas, M.P., Sullivan, K.A., Xu, K., Jacobson, D.A., et al. (2023). The genetic architecture of pain intensity in a sample of 598,339 U.S. veterans. Preprint at medRxiv, https://doi.org/10.1101/2023.03.09.23286958 https://doi.org/10.1101/2023.03.09.23286958.
